# Discovery of Cell-Intrinsic Regulators of Epstein-Barr Virus Infection via Targeted CRISPR Screening

**DOI:** 10.64898/2026.12.03.26368792

**Authors:** Nicolas M. Reinoso-Vizcaino, Jing Quan Lim, Jenna C. Grabowski, Alex Berkman, Yu Zhang, Elif Karakoc-Aydiner, Deniz Ertem, Jie Xiong, Wei-Li Zhao, Choon Kiat Ong, NIAID Centralized Sequencing Program, Christopher Melani, Mark Roschewski, Helen C. Su, Ahmet Ozen, Alexandra F. Freeman, Kennichi Dowdell, Jessica Durkee-Shock, Jeffrey I. Cohen, Micah A. Luftig

## Abstract

Epstein-Barr Virus (EBV) is a ubiquitous B-lymphotropic human herpesvirus linked to numerous malignancies and, more recently, multiple sclerosis. Human genetic variation leading to inborn errors of immunity has explained cell-extrinsic control of EBV infection *in vivo*. However, cell-intrinsic control of EBV remains incompletely understood. Here, employing a Cas9–ribonucleoprotein-based screen in primary B cells, we identified 11 new host factors that promote and 35 that restrict EBV-driven outgrowth. Restriction factors included BCR signaling regulators such as the phosphatases DUSP2 and PTEN that limit transformation. Notably, the ubiquitin-like modifier ISG15 was critical for early EBV-driven B-cell outgrowth. Mechanistically, free, unconjugated ISG15 together with USP18 suppresses type I IFN signaling amplification, determining EBV susceptibility. Finally, we identified rare, deleterious germ-line variants in UBA7, the ISG15 E1 enzyme, in patients with severe EBV-associated diseases, suggesting that ISG15 homeostasis may represent a risk factor for inadequate EBV control.

---

Epstein-Barr Virus (EBV), a gamma-herpesvirus, is among the most prevalent human pathogens, latently infecting approximately 90% of adults worldwide^1,2^. Like other herpesviruses, EBV establishes lifelong asymptomatic latency, primarily in memory B cells^3,4^, and primary infection in adolescence can cause infectious mononucleosis (IM), which typically resolves within weeks. Since its discovery in 1964, EBV has been strongly linked to cancer^5^, including B-cell lymphomas, such as Burkitt lymphoma, Hodgkin lymphoma, diffuse large B-cell lymphoma (DLBCL), post-transplant lymphoproliferative disorders (PTLD), and HIV-associated lymphomas, as well as nasopharyngeal and gastric carcinoma. It is also increasingly implicated in non-malignant diseases, including autoimmune disorders, most notably multiple sclerosis, for which it is now considered a major risk factor^6–9^.

Immune control of EBV infection depends on coordinated innate and adaptive responses, particularly involving CD8 and CD4 T cells and NK cells^10,11^. Inborn errors of immunity (IEI) impairing T- and NK-cell function markedly increase the risk of severe EBV-associated conditions, including fulminant IM, chronic active EBV infection (CAEBV), hemophagocytic lymphohistiocytosis (HLH), and B-cell lymphoproliferative disorders^12–15^. However, known germline mutations explain only about half of severe cases^16^, raising the question of which additional genetic factors, particularly cell-intrinsic regulators, shape susceptibility to EBV-driven transformation.

Support for the role of cell-intrinsic restriction mechanisms comes from the observation that EBV transforms primary B cells with relatively low efficiency, around 1%^17^. After infection, B cells undergo a transient hyperproliferative state with high metabolic demands^18^, leading to nucleotide depletion creating a metabolic barrier that promotes replicative stress and ultimately activates DNA damage responses (DDR)^19^. When damage is irreparable, the ATM/Chk2 signaling triggers senescence, accounting for a 5- to 10-fold reduction in EBV transformation efficiency^20^. A further 10- to 20-fold inefficiency remains unexplained, implying additional undefined intrinsic barriers.

Identifying host modulators of EBV-driven transformation has been limited by the inability to perform genome-wide loss-of-function screens in primary B cells. Recent time-resolved studies of early infection have shown how EBV reprograms B-cell chromatin accessibility and transcription to support immortalization^21–23^, with single-cell RNA-seq analysis revealing cell fates that emerge by day 2 and persist in established lymphoblastoid cell lines (LCLs). Here, we leveraged single-cell transcriptomic data from early infection to select candidate regulators and coupled this with Cas9–ribonucleoprotein (RNP) delivery in primary B cells to build a focused screening platform to systematically assess the contribution of these genes in EBV-driven transformation.

## Results

### Cas9-RNP-based screen reveals new host factors that modulate EBV-associated B-cell transformation

To identify host factors modulating EBV-driven transformation in primary B cells, we established a Cas9-RNP-based screening platform that quantifies the effects of gene knockout on EBV-infected B-cell outgrowth. We used CD46 as a surrogate marker for successful CRISPR editing, based on Akidil et al.’s finding that its deletion does not affect the overall B cell transcriptome and survival^24^. Purified CD19+ B cells were electroporated with sgRNA-Cas9 complexes targeting CD46 and a gene of interest (three pooled sgRNAs per gene), then infected with EBV strain B95.8 (Figure 1a). Proliferation was quantified by FACS counting CD19+/CD46- cells at days 7, 14, and 21 post-infection, relative to CD46-only controls. As proof of concept, knocking out known LCL dependency genes (*IRF4*, *c-MYC*, and *RBPJ*)^25–30^ significantly reduced CD46- cell proliferation at days 7, 14, and 21 (Figure 1b-d), whereas perturbing transformation suppressors like *CHEK2* and *TP53*^20,31^ increased outgrowth, with the largest effect at day 21 (Figure 1b-d).

**Figure 1:**
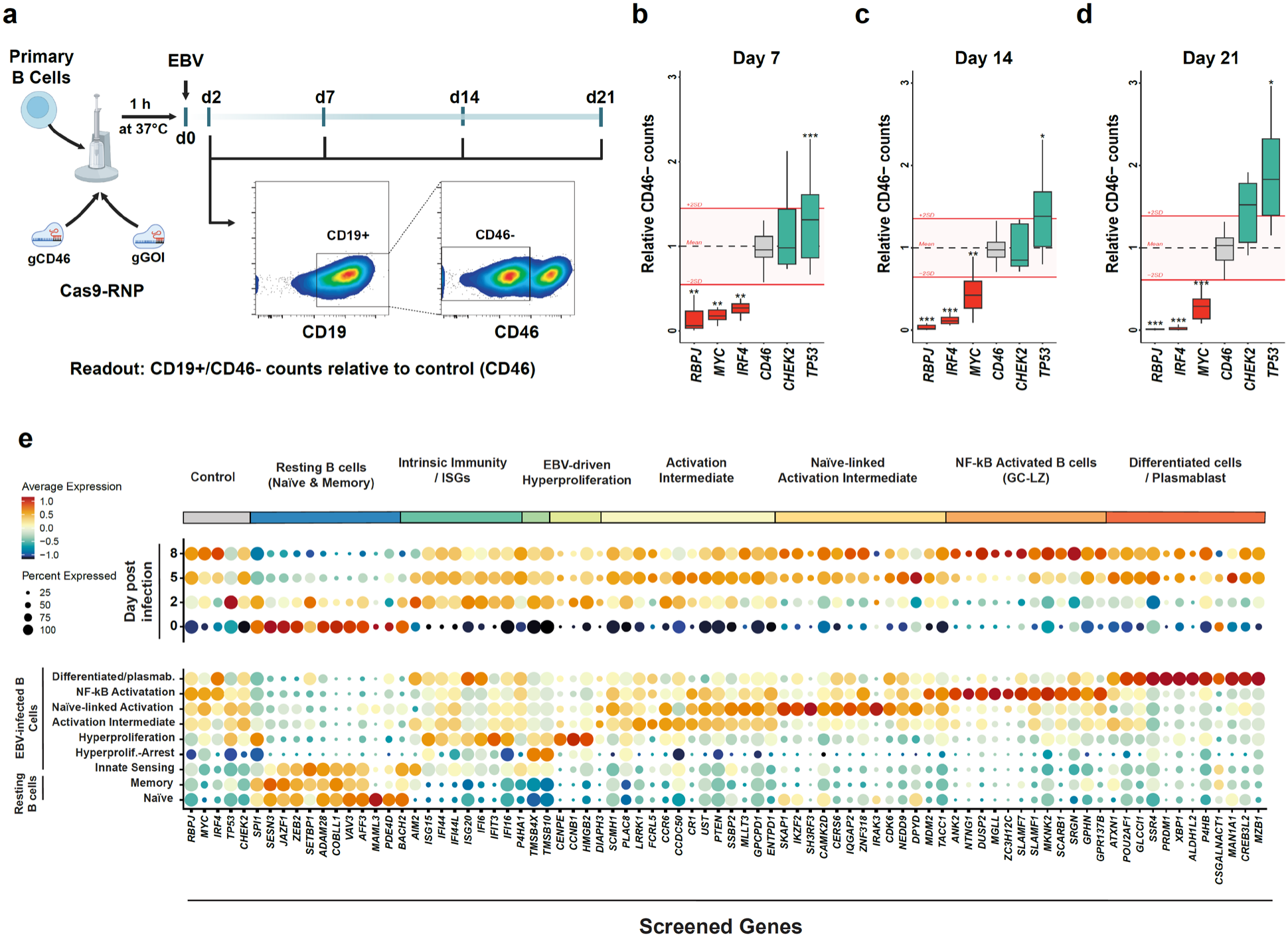
CRISPR-Cas9 RNP Screening Strategy for Host Gene Discovery. a) Experimental design and gating strategy. Primary human B cells were electroporated with Cas9-RNP complexes co-targeting CD46 and a gene of interest (GOI; three pooled sgRNAs per gene) and infected with EBV (strain B95.8) 1 h later. Edited cells were tracked by loss of surface CD46. Proliferation was quantified by a double normalization, with CD19⁺/CD46⁻ counts at days 7, 14, and 21 first normalized to CD19⁺ counts at day 2 and then expressed relative to the CD46-only (gCD46) control (relative growth). b–d) Relative CD19+/CD46- cell counts at day 7 (b), day 14 (c), and day 21 (d) post-infection for the indicated knockouts. Targeting RBPJ, MYC, or IRF4 reduced proliferative CD46- cells relative to gCD46 controls (red boxes), whereas targeting CHEK2 or TP53 increased them (green boxes). Data are box-and-whisker plots summarizing at least 8 individual transfections from at least 3 independent donors (center line, median; whiskers, standard deviation). Red lines indicate the control mean ± 2 s.d. Significance was assessed by Welch ANOVA with Benjamini–Hochberg FDR correction (q < 0.05, *; q < 0.005, **; q < 0.001, ***). (e) Dot plot of the 78 screened genes, from re-analysis of published single-cell RNA-seq data of EBV-infected primary B cells (SoRelle et al., 2022). Dot color indicates average scaled expression and dot size the percentage of cells expressing each gene. Top, expression across days 0, 2, 5, and 8 post-infection; bottom, expression across EBV-infected B-cell states and resting B-cell subsets, with differential expression computed for each cluster relative to all other cells (Seurat FindAllMarkers). Trajectory categories are indicated above.

Because genome-wide screening is technically challenging in primary B cells, we focused on a curated gene set. Recent time-resolved single-cell transcriptomics of EBV-infected primary B cells (days 0, 2, 5, and 8) defined distinct infection-associated trajectories with unique transcriptional signatures, comprising cell states spanning innate antiviral restriction, hyperproliferative stress, memory B-cell precursors, GC-like activation, and plasmablast differentiation^21^. Re-analyzing this published dataset, we selected 78 representative targets that capture key features of each cell state (Figure 1e).

We identified 35 restriction and 11 dependency factors, whose perturbation significantly increased or decreased, respectively, the number of EBV-infected B cells proliferating at 21 days post infection (Figure 2a-b, Table S1). Among the newly identified restriction factors, regulators of BCR signaling stood out, including the phosphatases DUSP2 (also known as PAC-1) and PTEN^32–34^, as well as immunoregulatory receptors like FCRL5 and CR1 (CD35) ^35,36^. DUSP2 and PTEN attenuate MAPK^37–39^ and PI3K/Akt signaling, respectively^40–42^. Both are downstream of viral LMP1 and LMP2A signaling, which drive proliferation and survival of EBV-transformed cells (Figure 2c). To assess whether these pathways were affected, we measured Erk1/2 and Akt phosphorylation at day 14 post-infection. DUSP2-targeted cells showed increased pErk1/2 (T202/Y204) (Figure 2d-e) and elevated phospho-p38 (T180/Y182) ( Figure 2d-e, Extended Figure 1a-b), whereas PTEN-perturbed cells exhibited elevated pAkt (S473) (Figure 2d-e, Extended Figure 1a).

**Figure 2.**
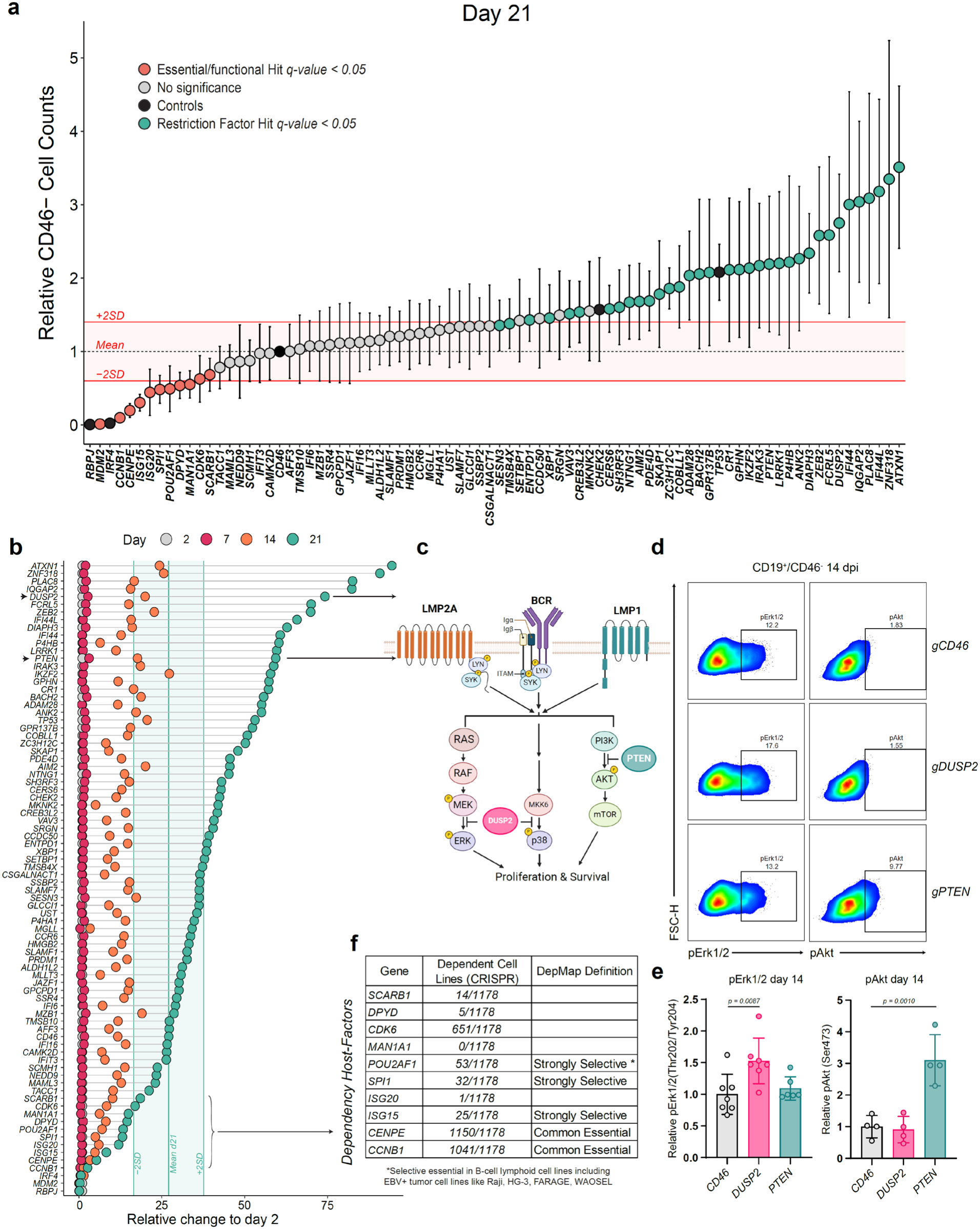
Cas9-RNP based screen reveals new host factors that modulate EBV-associated B-cell Transformation. a) Ranked relative CD46- cell counts at day 21 post-infection for the screened genes, relative to the gCD46-only control (black dots). Red and green dots denote dependency and restriction-factor hits, respectively; grey, not significant. Dots and error bars show the mean and 95% confidence interval (CI). Red lines indicate the control mean ± 2 s.d. n = 8 replicates from at least 2 independent donors. Significance was assessed by Welch ANOVA with two-stage step-up (Benjamini, Krieger and Yekutieli) FDR correction (q < 0.05). b) Relative growth normalized to total CD19+ counts on Day 2, with data shown for day 7 (pink), day 14 (orange), and day 21 (teal). Grey dots represent the Day 2 baseline counts. The mean relative growth of CD46-targeted cells on Day 21 and the corresponding ±2 SD interval are indicated. Arrowheads indicate DUSP2 and PTEN. c) Schematic diagram illustrating the putative roles of PTEN and DUSP2 in downstream signaling cascades of BCR, LMP1, and LMP2A. d) Representative phospho-flow cytometry analysis of pErk1/2 (T202/Y204) and pAkt (S473) in CD19⁺/CD46⁻ gated populations from gDUSP2-, gPTEN-, and gCD46-targeted cells at day 14 post-infection (representative of 2 independent experiments). (e) Quantification of phosphorylation relative to the gCD46 control. Bars, mean; error bars, s.d.; each point is an independent transfection. Significance was assessed by one-way ANOVA with Dunnett’s test. (f) Newly identified host dependency factors and their CRISPR essentiality scores (DepMap Public 24Q4, Chronos algorithm); “dependent cell lines” is the number of lines dependent on each gene. Asterisk, selectively essential in B-cell lymphoid lines including EBV+ tumor lines (Raji, HG-3, FARAGE, WA-OSEL. See also Extended Figure 1 and Table S1.

As expected, several dependency factors matched known biology. *MDM2* targeting suppressed proliferation, consistent with its role in LCL survival^25^ and Nutlin-3-mediated inhibition of EBV transformation^31,43^. Similarly, loss of the EBNA2/EBNA3-associated transcription factor *SPI1*/*PU.1*^44–46^ impaired immortalization^25^. The broadly essential genes *CCNB1* and *CENPE* also scored as dependency factors, as expected for core cell-cycle regulators (Figure 2f). Notably, *POU2AF1*, encoding the B-cell-specific coactivator OCA-B^47–51^ and enriched at EBNA2 super-enhancers^29^, emerged as a dependency factor, consistent with its selective essentiality in B-cell lines including EBV+ lymphomas and DLBCL (Figure 2f, Extended Figure 1c)^52^.

### ISG15 homeostasis governs the proliferation capacity of uniquely early EBV-infected cells

Within the innate immunity cluster, ablation of some interferon-stimulated genes (ISGs), like *IFI44* and *IFI44L*, accumulated proliferative CD46-negative cells, consistent with an antiviral role, whereas loss of *ISG15* and *ISG20* unexpectedly decreased proliferation (Figure 3a-b). We focused on ISG15, a type I IFN-induced ubiquitin-like protein (UBL) and a key effector of the host antiviral response^53^. Cell Trace Violet (CTV) staining confirmed the screen result, as ISG15-targeted samples showed significantly fewer actively proliferating cells at day 7 and 14 post-infection (Extended Figure 2a). The phenotype was not strain-specific, occurring with M81 (type 1) and the recently isolated BL725^54^ (type 2) strains (Extended Figure 2b-c), and was EBV-specific, as *ISG15* loss did not abrogate outgrowth in mitogen-stimulated B cells (Extended Figure 2d). To rescue *ISG15* loss, we generated a pCEP-ISG15 episomal plasmid co-expressing a tdTomato reporter, confirming ISG15 re-expression in ISG15 KO LCLs (Extended Figure 2e-g). ISG15 overexpression in gCD46-targeted EBV-infected B cells increased outgrowth over 21 days and showed the same trend in gCD46/gISG15 double-targeted cells, although plasmid delivery variability in primary B cells limited statistical power (Extended Figure 2h–i). To exclude an effect on infectivity, comparable GFP⁺ fractions between ISG15-targeted and control cells infected with a GFP-expressing virus confirmed that ISG15 loss does not alter infection efficiency (Extended Figure 3a-b).

**Figure 3.**
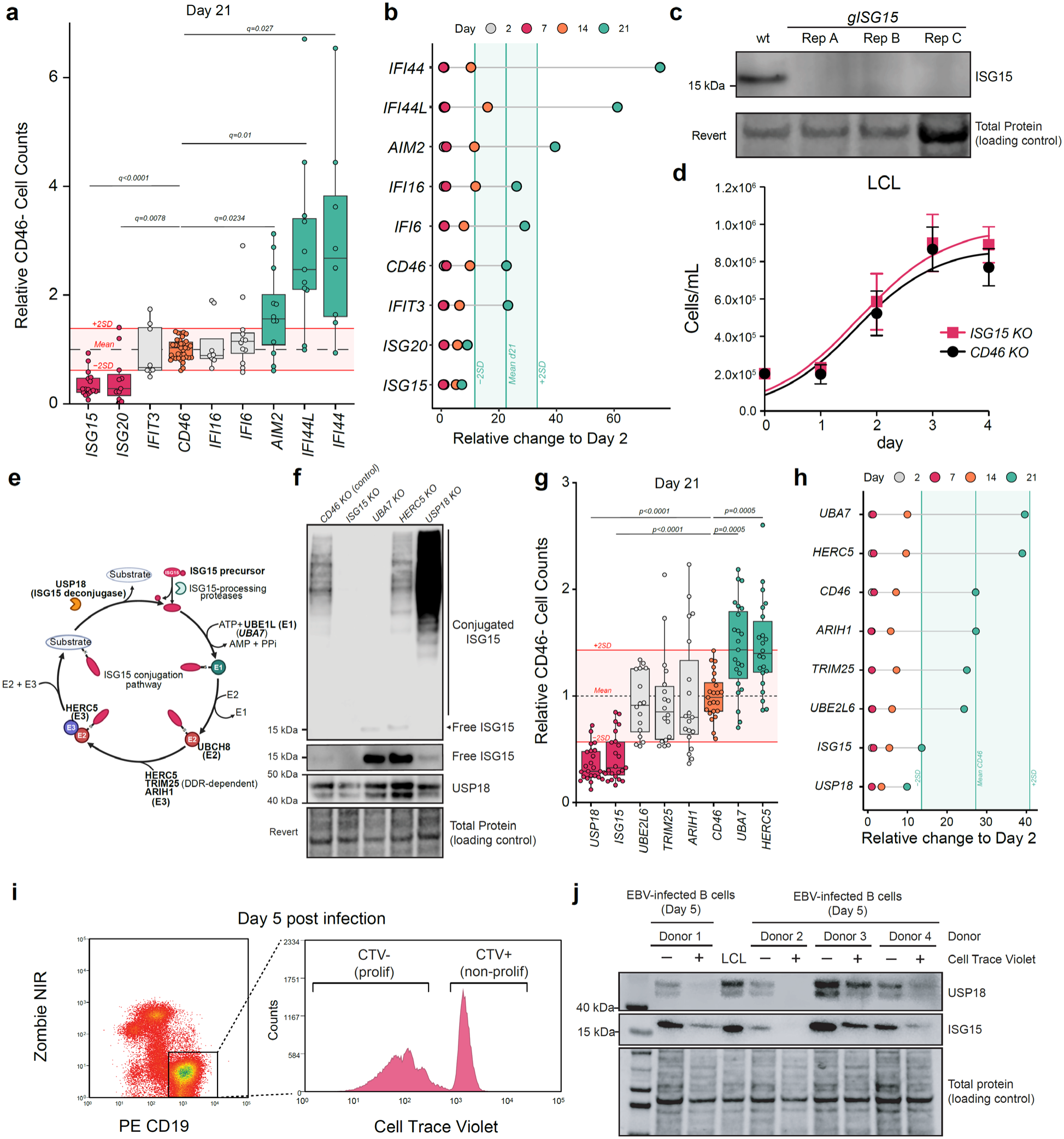
ISG15 homeostasis governs the proliferation capacity of early infected cells. a) Box plots of relative CD46- cell counts of the screened interferon-stimulated genes (ISGs) at day 21 post-infection. Green boxes indicate ISGs acting as restriction factors, while red boxes denote ISGs identified as dependency factors. Each point is an independent biological replicate; red lines, control mean ± 2 s.d. (center line, median; whiskers, s.d.; n = 8 replicates from at least 2 independent donors). Significance by Welch ANOVA with two-stage step-up (Benjamini, Krieger and Yekutieli) FDR correction (q < 0.05). b) Relative growth normalized to total CD19+ counts on Day 2 of different screened ISG, with data shown for day 7 (pink), day 14 (orange), and day 21 (teal). c) Western blot confirming ISG15 knockout in LCLs generated with Cas9–gISG15 RNP (wild type and three replicate clones). Total protein (REVERT), loading control. d) Comparison of growth curves between ISG15/CD46 KO LCLs (red) and CD46 KO LCL (black) obtained by trypan blue cell counting. (n=3; points, mean ± s.d.) e) Schematic diagram of ISG15 conjugation system (ISGylation) f) Western blot of free and conjugated ISG15 and USP18 across CD46-, ISG15-, UBA7-, HERC5-, and USP18-KO LCLs. Loss of the E1 enzyme UBA7 or E3 enzyme HERC5 increases free ISG15, whereas USP18 knockout accumulates conjugated ISG15. Total protein (REVERT), loading control. g) Box plots of relative CD46- cell counts at day 21 post-infection for ISGylation-machinery knockouts. Red boxes, knockouts reducing proliferation (*USP18*, *ISG15*); green boxes, knockouts increasing proliferation (*UBA7*, *HERC5*). Each point is an independent biological replicate; red lines, control mean ± 2 s.d. (center line, median; whiskers, s.d.; ≥4 independent donors per gene, exact n per gene in the Source Data). Significance by Welch ANOVA with Dunnett’s T3 test. h) Relative growth normalized to total CD19+ counts on Day 2 for different members of the ISGylation machinery, with data shown for day 7 (pink), day 14 (orange), and day 21 (teal). i) Gating strategy for sorting day-5 EBV-infected B cells. Live (Zombie NIR-) CD19+ cells were resolved by Cell Trace Violet (CTV) into proliferating (CTV-) and non-proliferating (CTV+) fractions. j) Western blot of USP18 and ISG15 in CTV- (proliferating) and CTV+ (non-proliferating) fractions of day-5 EBV-infected B cells across four donors, with an LCL reference. Total protein, loading control. See also Extended Figures 2, 3, and 4.

To test whether the ISG15 dependency was restricted to newly infected cells, we generated *ISG15*-KO LCLs. These proliferated normally, indicating that ISG15 becomes dispensable once transformation is established (Figure 3c–d). To map when this dependency is lost, we targeted *ISG15* at day 0, 7, 14, and 21 post-infection and tracked proliferation over 21 days. Growth was impaired through day 14 but unaffected by day 21, defining a window of ISG15 dependency during early infection (Extended Figure 4).

ISG15 acts as a post-translational modifier but also exists as a free intracellular and extracellular protein with suggested immunomodulatory functions^55–60^. Conjugation of ISG15 to target proteins (ISGylation) impacts cellular processes including protein translation, autophagy, protein stability, and the DNA damage response^61^, relying on a dedicated machinery comprising the E1-activating enzyme UBA7 (UBE1L), the E2 conjugating enzyme UBE2L6 (UBCH8), three E3 ligases (HERC5, ARIH1, and TRIM25), and the specific hydrolase USP18 (Figure 3e). To dissect the role of ISGylation, we targeted each member of the conjugation system. *UBA7* and *HERC5* KO LCLs showed elevated free ISG15, whereas *USP18* KO cells accumulated ISGylated proteins(Figure 3f). *USP18* ablation phenocopied *ISG15* loss, while deletions of *UBA7* and *HERC5* increased the number of CD46- proliferative cells (Figure 3g-h). Knockout of *UBE2L6*, *ARIH1*, and *TRIM25* caused no significant changes. Together, these data indicate that ISG15 role in EBV-driven B-cell transformation depends on its free form rather than on protein conjugation.

Beyond its enzymatic activity, USP18 acts as a scaffolding protein that competes with JAK1 for IFNAR2 binding, dampening type I IFN signaling^62–65^. Free ISG15 reinforces this loop by binding and stabilizing USP18, protecting it from SKP2-mediated proteasomal degradation^66,67^. That *USP18* loss phenocopies ISG15 loss implicates IFN-signaling suppression as the pivotal mechanism. To link this hub to the proliferating population, we sorted EBV-infected B cells at day 5 by CTV-based proliferation status (Figure 3i). Actively proliferating (CTV−) cells expressed higher free ISG15 and USP18 than non-proliferating (CTV+) cells (Figure 3j). Confirming the specificity of this hub, *USP18* loss did not impair the growth of mitogen-activated B cells (Extended Figure 2d).

### ISG15 and USP18 suppress type I IFN signaling to promote early EBV-infected B-cell proliferation

To confirm whether the regulation of type I IFN signaling drives the *ISG15* KO phenotype, we co-targeted *STAT1* and *STAT2* with *ISG15*. Disrupting this cascade restored the relative CD46-negative counts of *ISG15-*deficient early-infected B cells to CD46 KO levels, and deleting *STAT1* or *STAT2* alone conferred a proliferative advantage, underscoring the pathway’s control over early outgrowth (Figure 4a-c). ISG15 levels were significantly reduced in *STAT1* and *STAT2* KO (Extended Figure 5a). To define the transcriptional basis of this phenotype, we compared the transcriptomes of *ISG15* KO and *STAT1* KO cells at day 7 post-infection, showing negative correlation and a robust overlap of ISGs upregulated in *ISG15* KO and downregulated in *STAT1* KO (Figure 4d-e, Extended Figure 6a-b, Table S2). Gene Set Enrichment Analysis (GSEA) identified inversely enriched HALLMARK pathways, most significantly Interferon Alpha Response, Interferon Gamma Response, MYC Targets, and E2F Targets (Extended Figure 6c-d). RT-qPCR validated differential expression of selected ISGs, whereas *IFNA* and *IFNB* were unchanged, indicating that ISG15 modulates downstream IFNAR signaling without affecting upstream interferon production (Extended Figure 6e). Importantly, EBV latency gene and protein levels were unchanged in *ISG15* KO relative to *CD46* KO cells, ruling out altered viral latency as a driver (Extended Figure 6f–g). By contrast, *STAT1* KO cells showed increased LMP1 and LMP2A transcripts, possibly reflecting a shift toward a germinal-center light-zone-like state that favors outgrowth.

**Figure 4.**
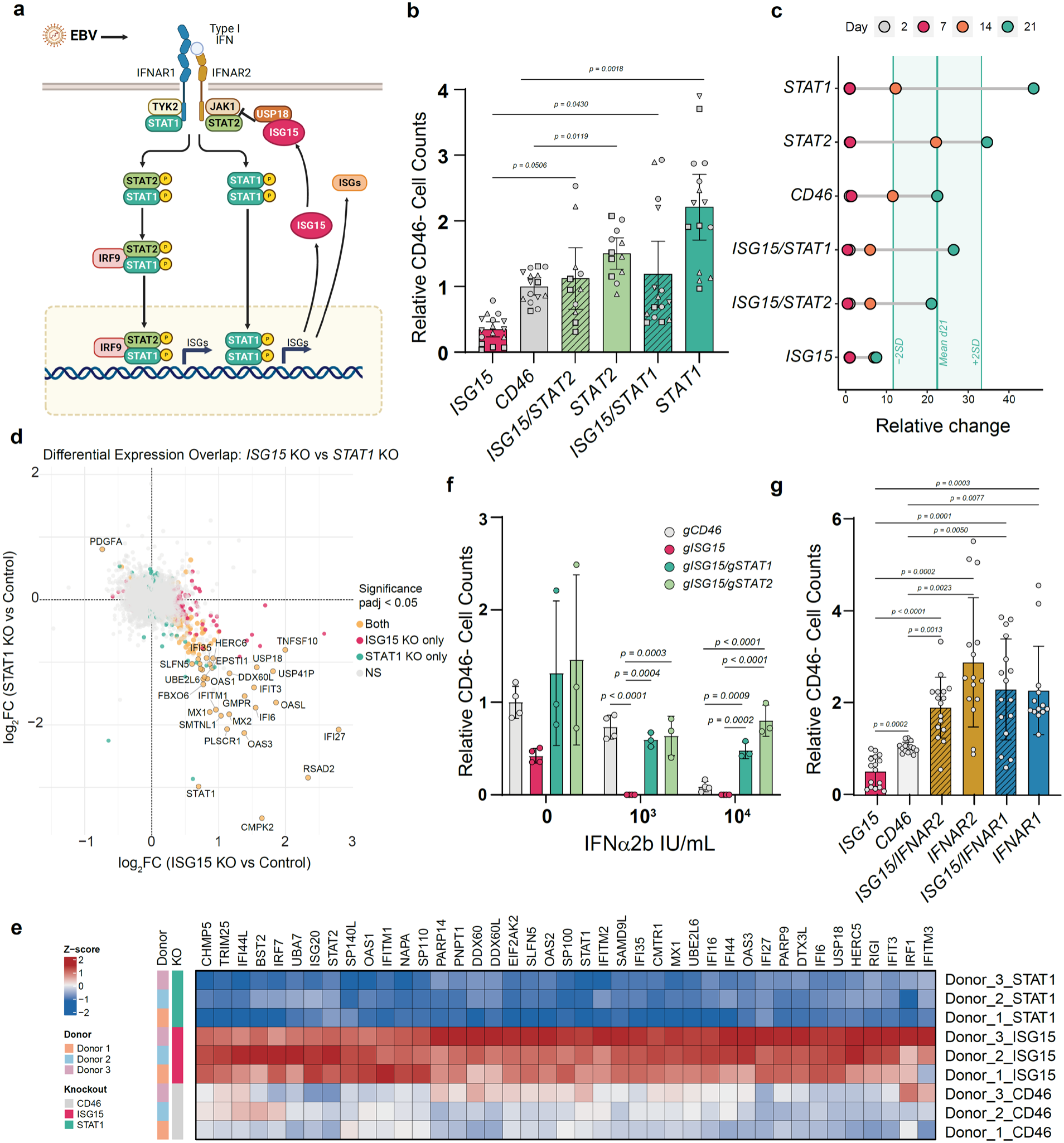
ISG15/USP18 suppress type I IFN signaling to promote early EBV-infected B-cell proliferation. **a)** Schematic diagram of the ISG15-USP18 axis mediating a negative feedback loop that attenuates type I interferon signaling. **b)** Bar plot displaying relative CD46⁻ cell counts at Day 21 post-infection. Solid bars represent single gene knockouts, while hatched bars indicate double knockouts (ISG15/STAT1 and ISG15/STAT2). Individual data points are overlaid and shaped by donor origin. Bars, mean; error bars, 95% CI; ≥3 independent donors per gene. Statistical differences were assessed using Brown-Forsythe and Welch’s ANOVA, followed by Dunnett’s T3 multiple comparisons test. **c)** Relative growth normalized to total CD19+ counts on Day 2, with data shown for day 7 (pink), day 14 (orange), and day 21 (teal). **d)** Scatter plot of the overlap of differentially expressed genes between *ISG15* KO vs. Control and *STAT1* KO vs. Control at Day 7 post-infection. Red, significant only in ISG15 KO; green, significant only in STAT1 KO; orange, significant in both (adjusted P < 0.05). n = 3 per genotype. **e)** Heatmap showing normalized Z-scores of mRNA expression levels for ISGs in CD46- sorted EBV-infected cells at day 7 post-infection. n = 3 per genotype. **f)** CD46- cell counts relative to untreated CD46-KO cells across IFN-α2b doses. Each data point is an independent transfection from a single donor; bars, mean; error bars, s.d. Statistics by two-way ANOVA (KO × IFN concentration) with Tukey’s test; the *P*-values shown are from planned one-way ANOVAs with Tukey’s test at IFN 10³ and 10⁴ comparing knockouts within each dose. **g)** Relative CD46- cell counts at day 21 post-infection. Solid bars, single knockouts; hatched bars, double knockouts (*ISG15*/*IFNAR1*, *ISG15*/*IFNAR2*). Individual points are independent transfections, shaped by donor origin (4 donors); bars, mean; error bars, s.d. Significance by one-way ANOVA with Tukey’s multiple-comparisons test. See also Extended Figures 5 and 6, and Table S2.

To investigate how knockout cells respond to exogenous type I IFN, we treated B cells with IFN-α2b (0, 10^3^, and 10^4^ IU/mL) on the day of infection and measured effects on EBV-induced B-cell transformation. *ISG15* loss rendered early-infected B cells markedly more IFN-sensitive, failing to generate LCLs at the tested doses (Figure 4f), whereas targeting *STAT1* or *STAT2* caused desensitization (Extended Figure 5b). Importantly, both *ISG15-STAT1* and *ISG15-STAT2* double KO cells were more resistant to exogenous IFN-α2b than controls (Figure 4f). Because STAT1 and STAT2 also participate in type II and type III IFN signaling, we selectively perturbed the type I cascade by targeting *IFNAR1* and *IFNAR2*. Deleting either receptor, alone or together with *ISG15*, increased proliferation above control levels (Figure 4g). Thus, *STAT1* or *STAT2* deletion restores ISG15 KO growth only to control levels, whereas receptor ablation renders early-infected B cells fully insensitive to ISG15 loss. *USP18* KO phenocopied *ISG15* KO in these assays, with co-deletion of *STAT1* or *STAT2* (Extended Figure 5c) or of *IFNAR1* or *IFNAR2* (Extended Figure 5e) rescuing the *USP18* KO phenotype. Together, these findings establish loss of control over type I IFN signaling in early infection as a key driver of the ISG15/USP18-associated phenotype.

### The ISG15/USP18 axis maintains type I IFN resistance in established LCLs

Given that the ISG15/USP18 axis controls type I IFN signaling early in infection, we hypothesized it also underlies IFN resistance in established LCLs^68,69^. We therefore treated *ISG15*, *USP18*, *UBA7*, and *HERC5* KO LCLs with IFN-α2b. Loss of *ISG15* or *USP18* did not impair baseline proliferation but markedly increased IFN sensitivity, significantly reducing growth even at 100 IU/mL within 72 h (Figure 5a). In contrast, *UBA7* and *HERC5* KO cells were unaffected. The proliferation impairment in *ISG15* and *USP18* KO cells was not due to increased cell death (Extended Figure 7a). Instead, IFN-α2b induced cell-cycle arrest in ISG15 KO cells, with fewer cells in S-phase and accumulation in G2/M (Figure 5b–c). *ISG15* and *USP18* KO cells showed higher basal and IFN-induced phosphorylation of STAT1 (Y701, S727) and STAT2 (Y690) (Extended Figure 7b–g). IFN treatment also significantly reduced EBV latency proteins (LMP1, EBNA1, EBNA2, and EBNA3A) in *ISG15* KO LCLs, but not in *CD46* KO or *UBA7* KO cells (Extended Figure 7h–i).

**Figure 5:**
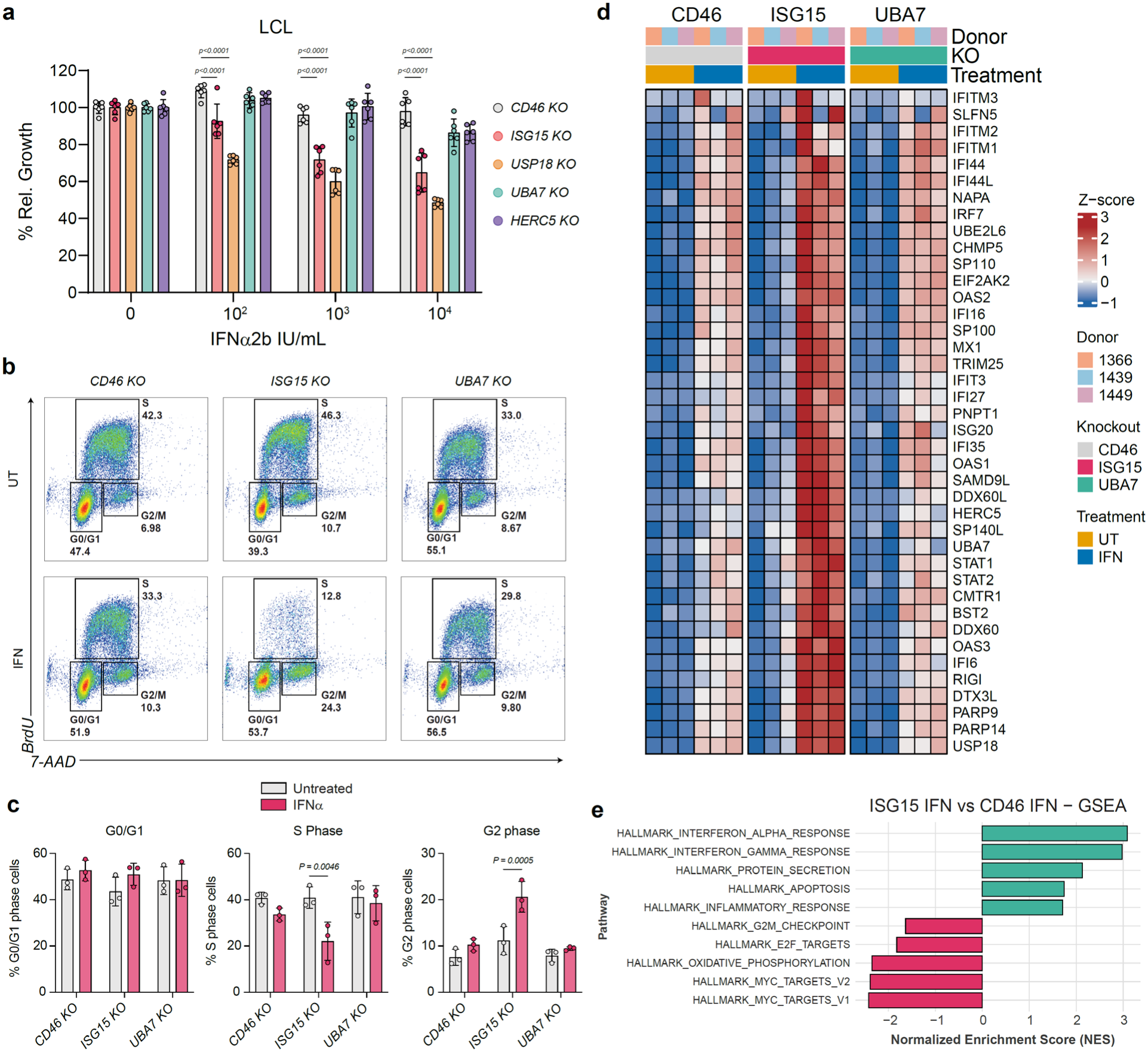
The ISG15/USP18 axis maintains type I IFN resistance in established LCLs. **a)** Relative growth of LCLs at 72 hours post-treatment with varying concentrations of IFNα2b (IU/mL), measured using CellTiter-Glo. Bars, mean; error bars, s.d.; n=3. Statistical significance was assessed using two-way ANOVA followed by Tukey’s multiple comparisons test. **b)** Representative FACS plot showing BrdU incorporation (y-axis) versus DNA content (x-axis, measured by 7-AAD) in LCLs treated with and without IFNα2b (1000 IU/mL) for 72h. **c)** Quantification of cell cycle phases based on BrdU incorporation and DNA content. Percentages were calculated using the gating strategy shown in panel B. Each point is an independent biological replicate. Bars, mean; error bars, s.d.. Statistical significance was assessed using two-way ANOVA followed by Tukey’s multiple comparisons test. **d)** Heatmap showing normalized Z-scores of mRNA expression levels for ISGs in LCLs treated with or without IFN-α2b for 24 hours. n = 3 per genotype. **e)** Bar plot showing significantly enriched Hallmark pathways identified by GSEA comparing IFN-treated *ISG15* KO versus IFN-treated *CD46* KO LCLs. Positively enriched pathways (enriched in *ISG15* KO) are shown in green, while negatively enriched pathways (enriched in *CD46* KO) are shown in red. See also Extended Figures 7 and 8 and Table S3.

To define the transcriptional basis of ISG15 KO IFN hypersensitivity, we compared transcriptomes of IFN-treated and untreated cells. IFN-α2b treatment for 24 h led to significant upregulation of ISGs across all LCLs (Figure 5d-e, Extended Figure 8a-c, Table S3). *ISG15* KO LCLs showed a quantitative increase in ISGs upon IFN treatment compared to controls (Figure 5d, Extended Figure 8d), with no baseline differences in ISGs expression (Extended Figure 8e). GSEA of this comparison revealed positive enrichment of Interferon alpha and gamma response, apoptosis, and inflammatory response signatures, along with a negative enrichment of MYC targets, oxidative phosphorylation, E2F targets, and G2M checkpoint pathways, consistent with the proliferation defects (Figure 5e). Together, these findings show that the ISG15/USP18 axis sustains type I IFN resistance in established LCLs, safeguarding viral latency and proliferation in the presence of IFN.

### Germline SNVs in *UBA7* are linked to EBV+ pathologies

To determine whether imbalanced ISG15 homeostasis has clinical consequences in EBV-associated pathologies, we screened patients with severe EBV-related diseases for germline mutations in ISGylation genes (*ISG15*, *USP18*, *HERC5*, *TRIM25*, *ARIH1*, *UBE2L6*, and *UBA7*), reasoning that loss-of-function (LoF) variants might correlate with severe EBV+ disease. Querying a cohort of 140 patients with diverse severe EBV-linked diseases, we identified patient P1, carrying a rare, heterozygous, predicted-deleterious germline variant in *UBA7* (Figure 6a-b, Table 1). P1 was diagnosed with angioimmunoblastic T-cell lymphoma (AITL), in which, despite the malignant clone being of T-cell origin, numerous EBV-positive large B-cell blasts populate the tumor microenvironment. This patient carried a heterozygous missense variant in exon 7 of *UBA7* (GRCh38 chr3:g.49812150C>T, rs1178306165, NP_003326.2:p.Gly251Arg; G251R). We then examined a second cohort of 168 patients, including EBV-positive and EBV-negative T-cell lymphomas such as AITL, hepatosplenic T-cell lymphoma (HSTL), and NK/T-cell lymphoma (NKTL), 46 of them from publicly available whole-genome sequenced NKTL datasets^70,71^. We identified patient P2, diagnosed with EBV-associated NKTL, harboring a heterozygous missense variant in exon 16 of *UBA7* (GRCh38 chr3:g.49809645C>T, rs370075283, NP_003326.2:p.Arg662His; R662H). Searching the NIH NIAID Division of Intramural Research centralized sequencing database for additional individuals with variants in UBA7 or other conjugation-machinery components, we identified two more patients. Patient P3, with a previously undiagnosed immune defect, presented with severe infections, including recurrent human papillomavirus, molluscum contagiosum, Candida infections, pneumonia, and high level EBV viremia (>100,000 copies/mL), who carried a heterozygous missense variant in exon 24 of *UBA7* (GRCh38 chr3:g.49805346C>T, rs1350463976, NP_003326.2:p.Glu1001Lys; E1001K). Patient P4 presented with high level EBV-viremia (>40,000 copies/mL) and inflammatory bowel disease and bore a heterozygous missense variant in exon 12 of *UBA7* (GRCh38 chr3:g.49810656 A>G, rs780999608, NP_003326.2:p.Ile443Thr; I443T).

**Figure 6.**
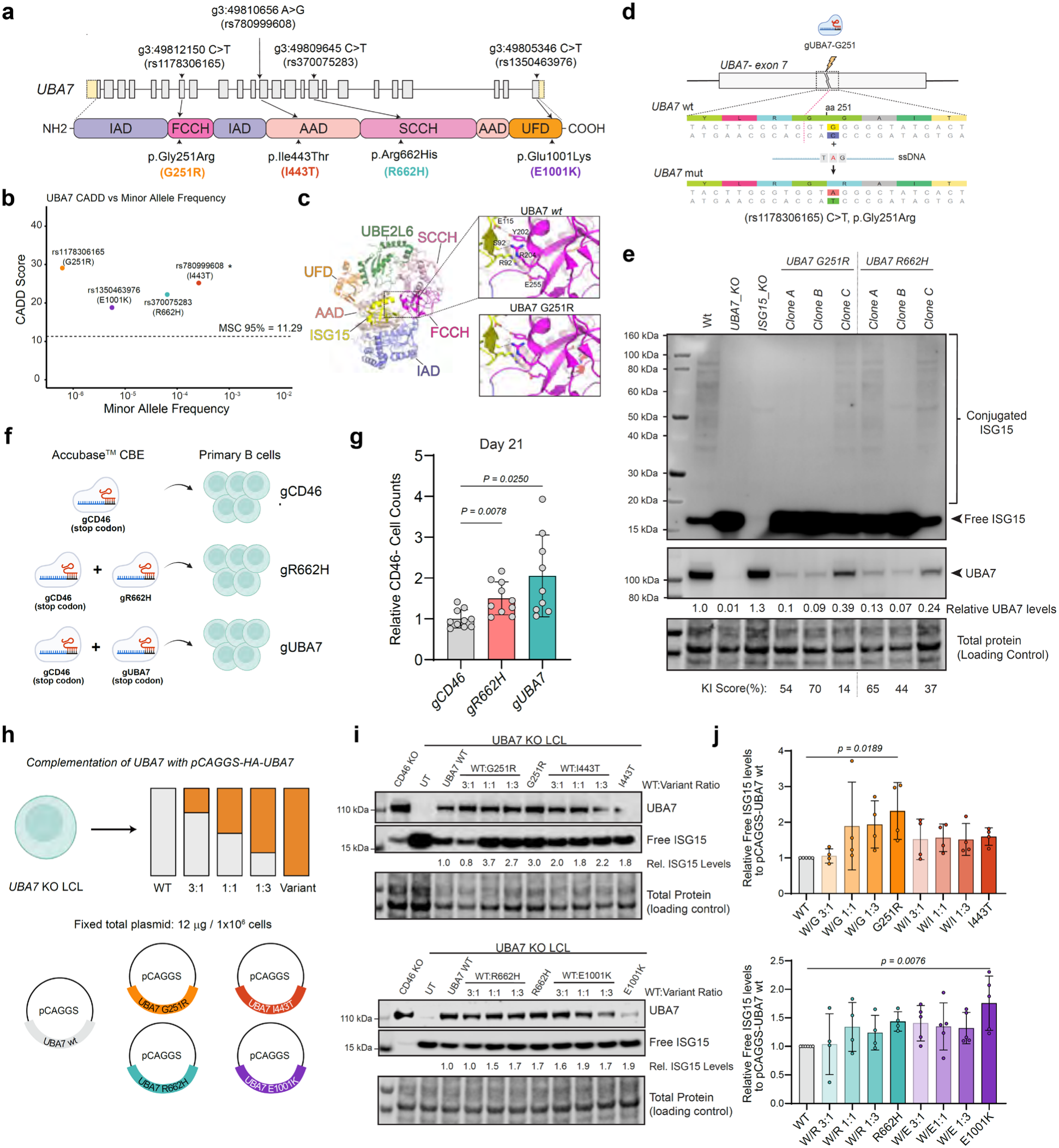
*UBA7* heterozygous germline SNVs are deleterious for ISGylation leading to increased free ISG15. **a)** Exon–intron organization of UBA7 and its protein domains, with the position of each patient single-nucleotide variant (SNV) indicated. IAD, inactive adenylation domain; FCCH, first catalytic cysteine half-domain; AAD, active adenylation domain; SCCH, second catalytic cysteine half-domain; UFD, ubiquitin-fold domain. **b)** Scatter plot showing CADD scores and minor allele frequencies (MAF) of UBA7 variants from gnomAD, except for I443T (asterisked; CADD from Ensembl and MAF from the Avon study). The mutation significance cutoff (MSC), representing the 95% confidence interval of CADD scores, is shown with a dashed line. **c)** PyMOL-rendered structure of the double loaded UBA7-UBE2L6-ISG15 complex (adapted from Afsar *et al*., 2023). A magnified view of the ISG15/UBA7-FCCH domain interface is shown in the top-right inset. The bottom-right inset depicts a simulation of the G251R substitution, highlighting steric clashes within a loop critical for ISG15 interaction. Protein components are colored as follows: ISG15 (yellow), UBE2L6 (green), and UBA7 domains; inactive adenylation domain (IAD, slate blue), active adenylation domain (AAD, salmon), first catalytic cysteine half domain (FCCH, pink), second catalytic cysteine half domain (SCCH, light pink), and ubiquitin-fold domain (UFD, orange). **d)** Knock-in strategy to generate UBA7 SNVs in LCLs by co-transfecting Cas9-RNP complexes and ssDNA templates; wild-type and edited (G251R) sequences shown. **e)** Western blot of LCL clones harboring *UBA7* G251R or R662H (three clones each) with wild-type, *UBA7*-KO, and *ISG15*-KO controls, probed for conjugated and free ISG15 and UBA7. KI score (%) and relative UBA7 levels are shown below; total protein, loading control. UBA7 destabilization associates with increased free ISG15 and reduced conjugated ISG15. **f)** Cytosine base-editing (CBE; Accubase) strategy introducing R662H (or a UBA7 stop codon) together with a CD46 stop-codon guide in primary B cells. **g)** Relative CD46⁻ cell counts at day 21 post-infection for gCD46, gR662H, and gUBA7 primary B cells. Each point is an independent transfection (3 donors); bars, mean; error bars, s.d. Significance by Brown–Forsythe and Welch ANOVA with Dunnett’s T3 multiple-comparisons test. **h)** Schematic of UBA7-KO LCL complementation with pCAGGS-HA-UBA7 (wild type or variant) at fixed total plasmid (12 µg per 1×10⁶ cells) and varying WT:variant ratios. **i)** Western blot of UBA7-KO LCLs complemented with wild-type or variant UBA7 (G251R, I443T, R662H, E1001K) at the indicated WT:variant ratios, probed for UBA7 and free ISG15; relative ISG15 levels shown below; total protein, loading control. **j)** Free ISG15 relative to pCAGGS-UBA7 wild type for G251R/I443T (top) and R662H/E1001K (bottom). Each point is an independent experiment; bars, mean; error bars, s.d.. Significance by one-way ANOVA with Dunnett’s test. See also Extended Figures 9 and 10 and Table 1.

**Table 1.**
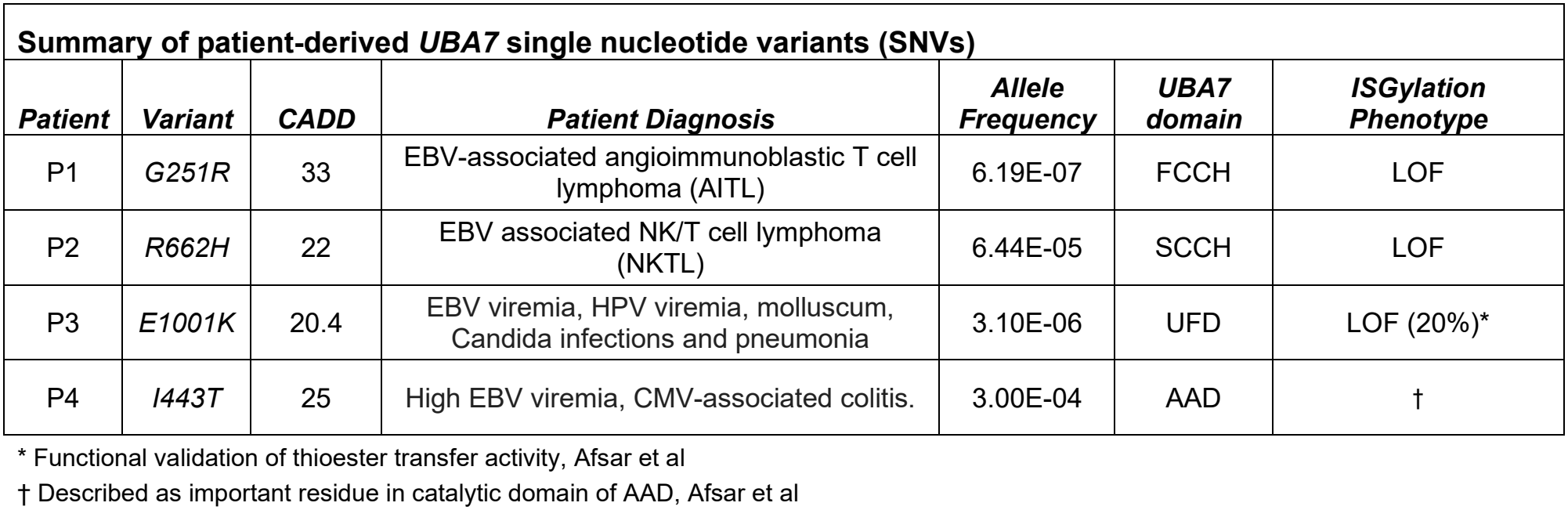
Summary of patient-derived *UBA7* single nucleotide variants (SNVs). This table includes associated clinical diagnoses, CADD scores, and minor allele frequencies (MAF) as reported in gnomAD. For the I443T variant identified in Patient P4, the CADD score was obtained from the Ensembl database, and the MAF was sourced from the Avon Longitudinal Study of Parents and Children. The table also indicates the location of each variant within annotated *UBA7* protein domains and the observed impact on ISGylation activity.

| ***Patient*** | ***Variant*** | ***CADD*** | ***Patient Diagnosis*** | ***Allele Frequency*** | ***UBA7 domain*** | ***ISGylation Phenotype*** |
|---|---|---|---|---|---|---|
| P1 | *G251R* | 33 | EBV-associated angioimmunoblastic T cell lymphoma (AITL) | 6.19E-07 | FCCH | LOF |
| P2 | *R662H* | 22 | EBV associated NK/T cell lymphoma (NKTL) | 6.44E-05 | SCCH | LOF |
| P3 | *E1001K* | 20.4 | EBV viremia, HPV viremia, molluscum, Candida infections and pneumonia | 3.10E-06 | UFD | LOF (20%)* |
| P4 | *I443T* | 25 | High EBV viremia, CMV-associated colitis. | 3.00E-04 | AAD | † |

\* Functional validation of thioester transfer activity, Afsar et al
† Described as important residue in catalytic domain of AAD, Afsar et al

Two of the four variants have been characterized^72^. The E1001K substitution decreased UBA7 activity by 80% *in vitro,* and isoleucine 443 is a highly conserved residue in the UBA7 activation domain^72^. The functional roles of G251R and R662H remain unknown. Glycine 251 lies in the first catalytic cysteine half-domain (FCCH) of UBA7, which structural studies of UBA7-UBE2L6-ISG15 complexes indicate is essential for ISG15 binding and activation (Figure 6c). Structural simulations of G251R predicted clashes within a loop directly engaging ISG15, suggesting this substitution distorts the FCCH domain (Figure 6c). To test this, we generated knock-in (KI) LCL clones carrying G251R (Figure 6d, Extended Figure 9a). Three limiting-dilution clones with KI efficiencies of 54% (A), 70% (B), and 14% (C) showed reduced ISGylated proteins and increased free ISG15 in proportion to KI efficiency (Figure 6e). Arginine 662 lies in a distal loop of the second catalytic cysteine half-domain (SCCH). Although R662H modeling predicted no major structural disruption, KI clones likewise showed elevated free ISG15 and reduced ISGylation (Figure 6e). Computational modeling supported these differences, with G251R markedly destabilizing UBA7 and its complexes with UBE2L6 and ISG15, E1001K disrupting the UBA7-UBE2L6 interface, I443T showing intermediate effects, and R662H minimal predicted impact (Extended Figure 10a–g). To test whether the variants are functionally hypomorphic, we complemented *UBA7* KO LCLs with wild-type or variant UBA7. Wild-type partially restored free ISG15 levels, whereas all four variants did so less efficiently (Figure 6h–j, Extended Figure 10h–i). Finally, to model the heterozygous state in primary cells, we used cytosine base editing to introduce R662H into primary B cells, which increased CD46- outgrowth much like UBA7 knockout (Figure 6f–g, Extended Figure 9b). Together, these data support a model in which deleterious heterozygous germline UBA7 variants that disrupt the free-to-conjugated ISG15 balance may act as risk factors for severe EBV-associated diseases.

## Discussion

Early infection events are critical for EBV, yet host-pathogen interactions during this phase remain poorly studied. By integrating single-cell expression analysis and Cas9-RNP screening, we identified 35 restriction and 11 dependency factors regulating EBV-driven B-cell transformation, yielding several insights. First, multiple BCR-signaling regulators act as restriction factors, revealing how modulation of survival pathways limits transformation. Second, ISGs, particularly ISG15 and its conjugation machinery, unexpectedly promote proliferation in early infection. Third, negative feedback on type I interferon signaling is critical for both early B-cell outgrowth and for interferon resistance in established LCLs. Finally, we identified rare, deleterious germline *UBA7* variants in patients with severe EBV-associated diseases, suggesting that disrupted ISG15 homeostasis may represent a risk factor for severe EBV disease in humans.

Restriction factors that dampen BCR signaling include CR1 and FCRL5 and the phosphatases DUSP2 and PTEN, which modulate signal transduction downstream of BCR and the EBV proteins LMP2A and LMP1^35,36,73^. DUSP2 inactivates Erk and p38 MAPKs, while PTEN limits PI3K/Akt activation, both pathways central to B-cell survival and apoptosis. In the context of cancer, PTEN is mutated or lost in a significant subset of GCB-DLBCL and is suppressed early during EBV infection by BHRF1 miRNAs^74,75^. Additionally, EBV exploits LMP1-driven DUSP2 downregulation to subvert MAPK suppression and prevent apoptosis^76^. Together, these findings position BCR-signaling regulation as a major component of intrinsic host defense that EBV disrupts through multiple mechanisms to enhance transformation.

Unexpectedly, we identified two ISGs among the dependency factors, *ISG15* and *ISG20*, promoting EBV-driven proliferation. ISG20, a 3′→5′ exonuclease with broad antiviral activity, is likely evaded by EBV through its chromatinized episomes^77^, though its specific contribution to EBV-driven proliferation remains to be defined. ISG15 is a ubiquitin-like protein strongly induced by type I IFN that covalently modifies both cellular and viral proteins, controlling their functionality and stability^53^. For instance, ISGylation enhances STAT1 activation and reduces RIG-I abundance^78,79^. However, the ISG15-loss phenotype was independent of protein conjugation. Instead, ISG15/USP18-mediated negative regulation of IFNAR signaling was essential for proliferation of newly EBV-infected B cells and for type I IFN resistance in the LCL state. This aligns with prolonged ISG transcription in EBV+ Burkitt lymphoma lines lacking adequate USP18 expression^80^ and with the scaffolding role of USP18 in desensitizing tumor cells to type I IFN^81^. Consistently, EBV+ PTLD tumors exhibit higher ISGs expression, including ISG15, than EBV- cases^82^. Likewise, transcriptomic profiles from individuals with primary EBV infection show marked upregulation of type I and II interferon-regulated genes, underscoring their role in EBV control^83,84^.

Early studies demonstrated that EBV-infected primary B cells are sensitive to type I interferon treatment, especially during the first hours of infection, but as they become established LCLs, they develop resistance to interferon^69,85–89^. In humanized NSG mice, Gujer et al. showed that type I IFN, mainly from plasmacytoid dendritic cells, transiently reduces EBV load and CD8+ T-cell expansion without altering infection outcome^90^. Nevertheless, inborn errors in *STAT1*, *STAT2*, and *IFNAR2* are associated with severe EBV infections^91–93^, and recombinant IFN-α2b has been proven effective for treating low-grade EBV+ lymphomatoid granulomatosis in a phase 2 trial^94^, underscoring the role of type I IFN in limiting EBV pathogenesis.

EBV likely hijacks intrinsic immunity by sustaining high levels of free ISG15 that dampen excessive type I IFN signaling intracellularly or in a paracrine manner. After initial sensing and IFN induction, EBV counteracts this response through viral miRNAs that suppress IFN release and signaling^95,96^ and viral proteins. EBNA2 suppresses ISG expression in EBNA2-expressing B-cell lines^68,97^, EBNA3A and EBNA-LP modulate IFN expression^98^, and LMP1 and LMP2 antagonize antiviral signaling by targeting RIG-I and IFNAR for degradation, respectively^99,100^. LMP1 is notably dual-functional, repressing IRF3/IRF7-mediated type I IFN expression and Tyk2/STAT2 signaling^101^ yet activating IRF7, NF-κB, and STAT pathways to drive expression of ISGs^102,103^, including ISGylation-associated genes (*ISG15*, *UBA7*, *UBE2L6*, and *TRIM25*)^103^, and *STAT1*^104,105^. We propose that LMP1 thereby sustains a selective subset of ISGs. Supporting this, LMP1 promotes STAT1 DNA-binding without Y701 phosphorylation typically required for IFN-induced activation^106^, and STAT1 phosphorylation state can alter its DNA-binding specificity^107^. This selective modulation may let EBV blunt broad antiviral effects while preserving immunomodulatory functions that support persistence and transformation. Alternatively, chronic ISG induction may render cells refractory to subsequent IFN exposure. In both scenarios, elevated ISG15 helps establish this refractory state.

Inborn errors of immunity (IEI) are a heterogeneous group of genetic disorders predisposing to severe or recurrent infections, autoimmunity, and lymphoproliferation, and next-generation sequencing (NGS) has accelerated their discovery^108,109^. Several IEI affecting T- and NK-cell functions confer EBV susceptibility^12,14,15^, including mutations in *ITK*^110,111^, *CD27*^112^, *CD70*^113^, *MAGT1*^114–116^, *TNFRSF9*^117^, *SH2D1A*^118^, *XIAP*^119^, and *IL27RA*^13^. However, to our knowledge, no intrinsic B-cell defect has been linked to heightened EBV susceptibility. We identified four patients with rare, missense germline *UBA7* variants and severe EBV-related complications, suggesting impaired ISGylation as a potential risk factor for inadequate EBV control. We frame these as genotype-phenotype associations rather than causal relationships, as it remains unknown whether some of the variants arose *de novo* or were inherited, and confirming pathogenicity and clinical causality will require further functional validation. Notably, the associated diseases extend beyond B-cell pathology, as P1 and P2 developed AITL and NKTL, respectively, in which EBV resides in B cells in the context of a T-cell lymphoma (AITL) and in T cells (NKTL), highlighting the potential of our approach to reveal broadly acting host factors. We note that AITL is not classically associated with elevated EBV loads, and how a heterozygous germline variant would drive selective expansion of EBV-infected B cells in the tumor microenvironment remains unclear; a somatic second hit removing the remaining UBA7 allele in EBV+ B cells is an intriguing possibility that awaits tumor-tissue analysis. Whether T-cell-intrinsic UBA7 loss also impairs surveillance of EBV-infected B cells is a further important direction.

In addition to the overt malignancies, patients with uncontrolled EBV infection and marked viremia also harbored rare *UBA7* variants. P3 had persistent high-level EBV viremia (>100,000 copies/mL) alongside severe HPV infections and immune dysregulation but no classic lymphoproliferative disorder, and P4 had early-onset inflammatory bowel disease with sustained EBV viremia (>40,000 copies/mL), suggesting ISGylation defects may contribute to a broader EBV-related spectrum than previously recognized. Although we found only *UBA7* variants, changes in any ISGylation component could plausibly confer risk in severe or unexplained EBV-associated disease.

Loss-of-function screens in LCLs and EBV+ Burkitt Lymphoma cell lines have defined dependency factors in established EBV+ B cells^25^, but complementary approaches were needed for the earliest transformation stages. Our platform combines targeted analysis of EBV-infected B-cell subsets with Cas9-RNP editing, enabling functional validation of genes that bulk analysis might miss. Nonetheless, the approach has several technical and biological limitations. The limited scalability of primary B-cell experiments precludes genome-wide screens; donor heterogeneity introduces variation in genetic background, baseline expression, B-cell subset composition, and transfection efficiency; and although on-target editing was confirmed, off-target effects cannot be excluded. Additionally, episomal plasmid delivery in primary B cells proved highly variable, limiting our ability to achieve full ISG15 complementation and preventing definitive causal rescue of the transformation phenotype. Despite these challenges, the platform identified clinically relevant genetic factors, establishing a powerful pipeline for discovering novel EBV susceptibility genes.

## Supporting information

Table S4 Synthetic sgRNAs

Table S6-Plasmids

## Data Availability

All data produced in the present study are available upon reasonable request to the authors

## Acknowledgements

This research was supported in part by the Intramural Research Program of the National Institutes of Health (1ZIAAI000913 to J.I.C., 1ZIAAI001059 to H.C.S.). The contributions of the NIH authors were made as part of their official duties as NIH federal employees, are in compliance with agency policy requirements, and are considered Works of the United States Government. The findings and conclusions described here are those of the authors and do not necessarily represent the views of the NIH or the U.S. Department of Health and Human Services. This work was also supported by National Institute of Health (NIH) grants R01-DE025994 and U01-CA275306 (to M.A.L.), and The Marmara University Scientific Research Projects Committee (BAPKO, ADEP Program, Grant ID 10788).

We thank Ashley Barry for assistance with viral preparations, and Gillian Horn for her collaboration in establishing the screening platform. We are also grateful to Danielle Burner and Yu Ming Li for valuable assistance in carrying out experiments on the project, but not ultimately included in the manuscript, and to Lynn Martinek, Javid Mohammed, and the Duke Cancer Institute Flow Cytometry Shared Resource for expert support with flow cytometry and cell sorting, and to the patients and their families for their participation. We thank Deniz Ertem, Salim Can, and Burkay Colak at Marmara University (Istanbul, Turkey) for patient care and technical support, Margaret Abaandou, Basak Kayaoglu, and Viktoriya Grinberg for regulatory and logistical support, as well as the Molecular Pathology Laboratory of the National Cancer Institute for assistance with DNA extractions. We thank Henri-Jacques Delecluse (DKFZ, Heidelberg) for the M81 strain of EBV and Ann Moormann (UMass Chan, Worcester, MA, USA), Jeff Bailey and Cliff Odour (Brown, Providence, RI, USA), and John Michael Ong’echa (KEMRI, Kisumu, Kenya) for BL725.

## Author Contributions

Conceptualization: N.M.R., M.A.L.

Data Curation: N.M.R., J.Q.L., C.K.O., N.C.S.P.

Formal Analysis: N.M.R., J.Q.L, C.K.O.

Funding Acquisition: M.A.L., J.I.C., H.C.S.

Investigation: N.M.R., M.A.L., J.Q.L, J.C.G, A.B, Y.Z., E.K., D.E., W.L.Z., C.K.O., C.M., M.R., H.C.S., A.O., A.F., K.D., J.D.K., J.I.C., N.C.S.P.

Methodology: N.M.R., M.A.L., J.Q.L, J.C.G, A.B., C.K.O., J.I.C.

Project Administration: M.A.L.

Resources: M.A.L., J.Q.L, Y.Z., E.K., D.E., W.L.Z., C.K.O., C.M., M.R., H.C.S., A.O., A.F., K.D., J.D.K., J.I.C.

Supervision: M.A.L.

Validation: N.M.R.

Visualization: N.M.R.

Writing – original draft: N.M.R., M.A.L.

Writing – review & editing: N.M.R., M.A.L., J.Q.L, J.C.G., A.B., Y.Z., E.K., D.E., W.L.Z., C.K.O., C.M., M.R., H.C.S., A.O., A.F., K.D., J.D.K., J.I.C., N.C.S.P.

## Extended Figures

**Extended Figure 1:**
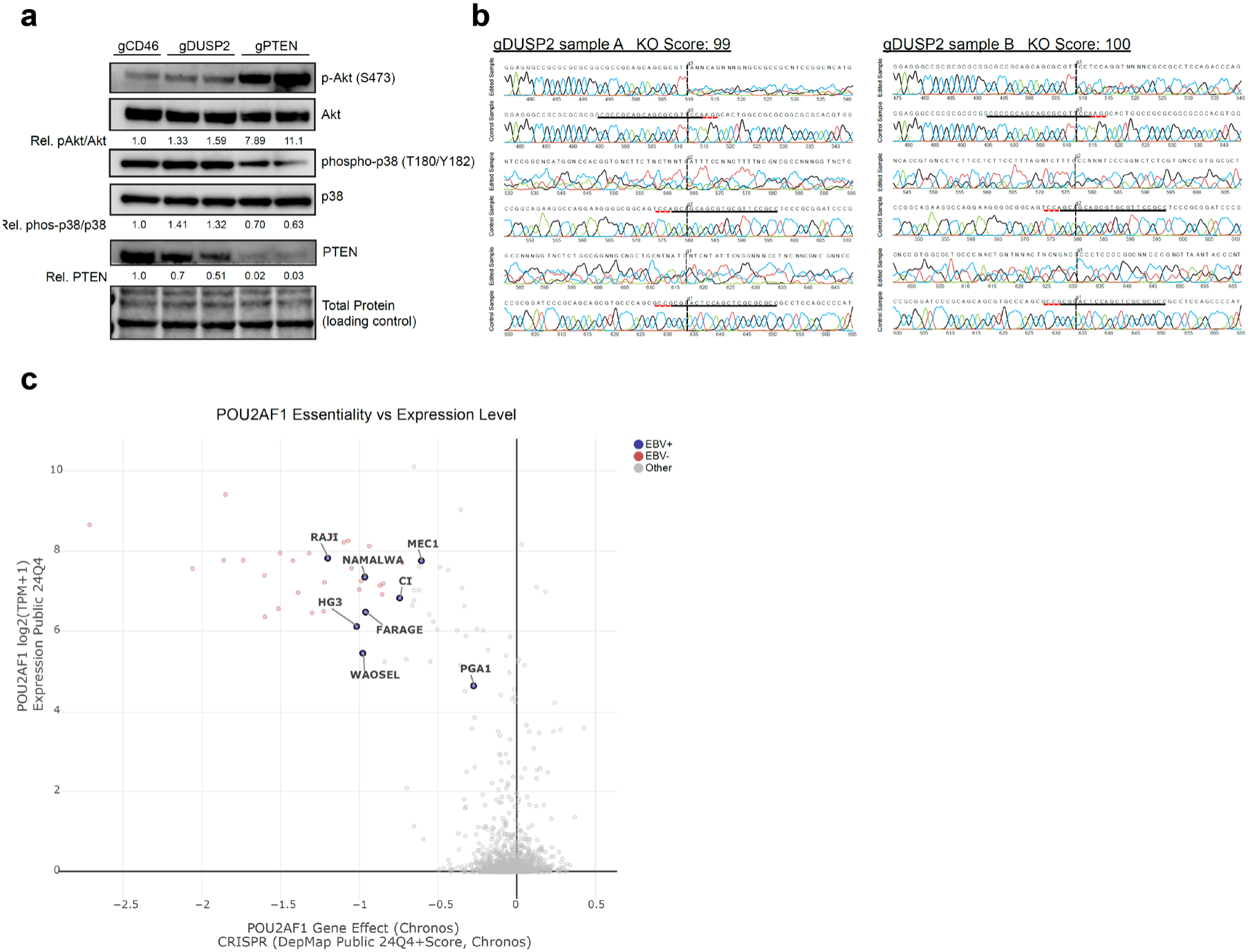
Validation of hits capture in Cas9-RNP screen, Related to Figure 2. **a)** Western blot analysis of phosphorylated and total Akt (Ser473) and p38 (Thr180/Tyr182) in CD46⁻ sorted populations at day 14 post-infection of Cas9-RNP-transfected B cells. Cells were transfected with RNPs targeting DUSP2 or PTEN, followed by EBV infection. **b)** Validation of *DUSP2* knockout through Sanger sequencing of gDUSP2-targeted cells. Chromatogram alignment of the targeted genomic region is shown for gDUSP2-targeted cells (top) and control LCLs (bottom). The positions of the three sgRNAs used to target *DUSP2* are indicated by solid lines, and corresponding PAM sequences are marked with red dashed lines. The knockout (KO) score was determined using the Synthego ICE (Inference of CRISPR Edits) analysis tool. **c)** Scatter plot showing gene essentiality (Chronos score; x-axis) versus expression (Log₂(TPM + 1); y-axis) of POU2AF1 across 1,178 cancer cell lines from the DepMap Public 24Q4+ dataset. EBV⁺ and EBV⁻ B cell lines are highlighted in blue and red, respectively. The distribution illustrates POU2AF1 expression is largely restricted to B-lineage cells and supports its lineage-specific dependency.

**Extended Figure 2:**
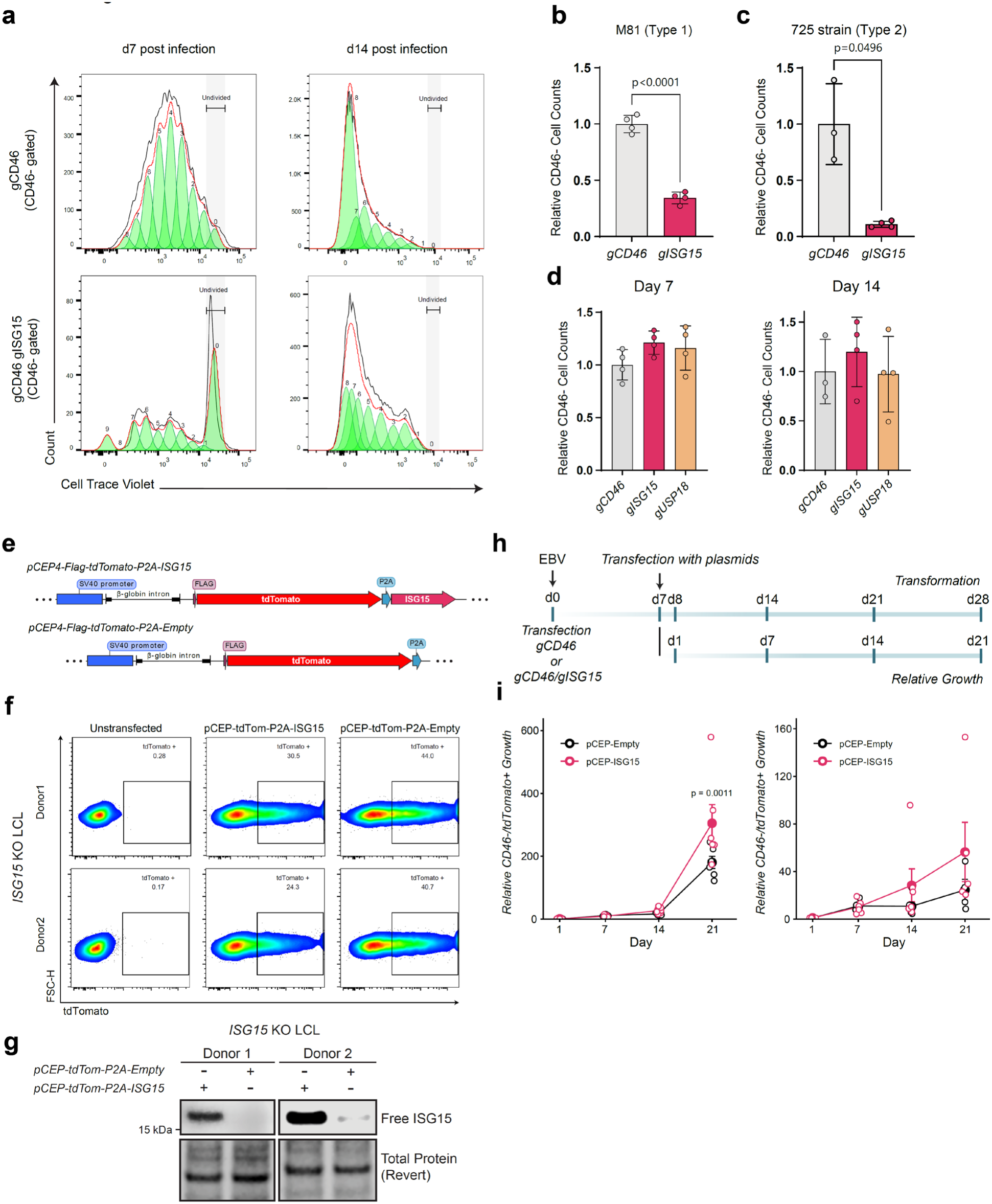
Impact of ISG15 loss on EBV-drive B cell outgrowth, Related to Figure 3. **a)** Proliferation profiles of gated CD46⁻ cell populations at days 7 and 14 post-EBV infection, measured by CellTrace Violet (CTV) dilution. The top panel shows cells transfected with Cas9-RNPs targeting CD46 alone; the bottom panel shows cells co-targeted for ISG15 and CD46. CTV was added 24 hours after transfection/infection to track proliferation through day 7. A second CTV labeling (spike-in) was performed on day 8 post-infection to assess proliferation up to day 14. Proliferation modeling was performed using the FlowJo proliferation tool. In the histograms, the black line represents the raw fluorescence intensity distribution, while green peaks and red lines indicate the number of cell divisions and the modeled proliferation fit, respectively. Statistical significance was determined using Welch’s t-test. **b,c)** ISG15-targeted B cells exhibited a significant reduction in the relative CD46^-^ cell counts by day 21 post-EBV infection across infections with two different EBV strains: M81 (Type 1) and 725 (Type 2). Each point is an individual transfection. Statistical significance was determined using Welch’s t-test. **d)** ISG15- and USP18-targeted primary B cells did not show amelioration in proliferation rates on days 7 and 14 relative to control under stimulation with CD40L (5ng/mL), IL-21 (10ng/mL), and CpG ODN 2006 (2.5μg/mL). Each point is an individual transfection. Statistical significance was determined using Welch’s t-test. **e)** Schematic of the pCEP4 reporter plasmids co-expressing tdTomato and ISG15 (pCEP4-Flag-tdTomato-P2AISG15) or tdTomato alone (pCEP4-Flag-tdTomato-P2A-Empty) via a self-cleaving P2A peptide. **f)** Representative flow cytometry of tdTomato+ frequency in *ISG15*-KO LCLs after transfection with pCEP-tdTom-P2A-ISG15, pCEP-tdTom-P2A-Empty, or untransfected, shown for two donors. **g)** Western blot of free ISG15 in sorted tdTomato ISG15-KO LCLs transfected with pCEP-tdTom-P2A-ISG15 or pCEP-tdTom-P2A-Empty, for two donors, confirming ISG15 rescue. Total protein (REVERT), loading control. **h)** Experimental timeline for the *ISG15* rescue experiment. B cells were electroporated with Cas9-RNPs targeting either *CD46*/ISG15 or *CD46* (Control) on day 0, followed by EBV infection. Episomal plasmids (pCEP-ISG15 or pCEP-Empty) were transfected at day 7 post-infection. CD46-/tdTomato⁺ cell outgrowth was tracked to day 28 post-infection (day 21 post-transfection) and for relative growth quantification, CD46^-^/tdTomato⁺ counts were normalized to day 1 post-transfection (day 8 post-infection). i) Relative CD46^-^/tdTomato⁺ cell counts at days 7, 14, and 21 post-transfection in gCD46 (left) or gCD46/gISG15 (right) B cells transfected with pCEP-ISG15 or pCEP-Empty. Each point represents an independent transfection; lines, mean; error bars, SEM. Statistical significance by 2-way ANOVA with Šídák’s multiple comparisons test.

**Extended Figure 3:**
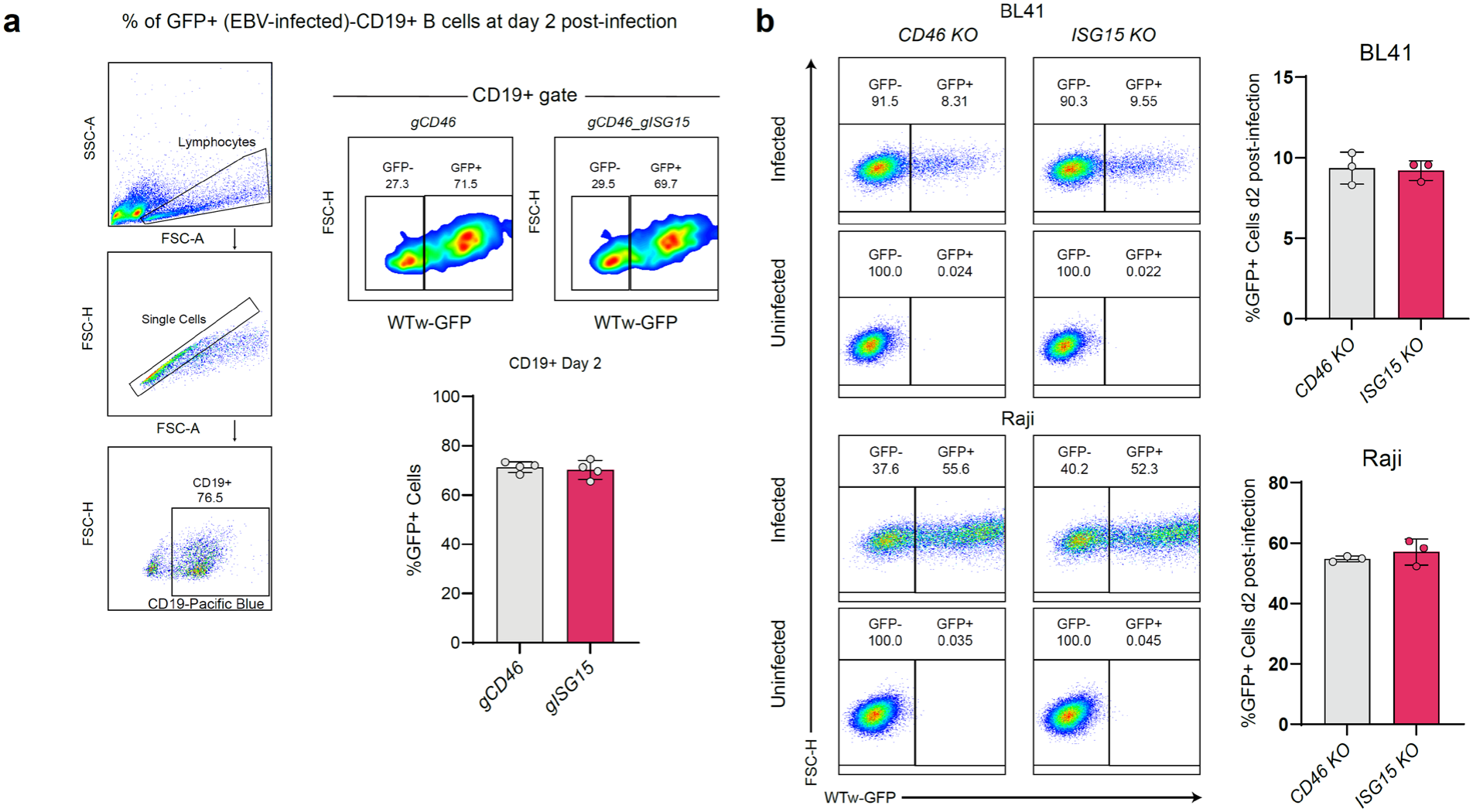
ISG15 loss does not alter EBV infection efficiency. Related to Figure 3. **a)** EBV infectivity in primary B cells. Left, gating strategy (lymphocytes → single cells → CD19⁺). Right, representative flow cytometry of GFP⁺ (EBV-infected) cells within the CD19⁺ gate for B cells transfected with Cas9-RNP targeting CD46 (gCD46) or CD46+ISG15 (gCD46_gISG15), 2 days after infection with GFP-expressing WTw virus. Bar plot, percentage of GFP⁺ CD19⁺ cells at day 2. Each point is an individual transfection; bars, mean; error bars, s.d.. **b)** EBV infectivity in BL41 and Raji cell lines. Representative flow cytometry of GFP⁺ cells in *CD46*-KO and *ISG15*-KO BL41 (top) and Raji (bottom), infected or uninfected with GFP-expressing WTw virus. Bar plots, percentage of GFP⁺ cells at day 2 post-infection. Each point is an independent biological replicate; bars, mean; error bars, s.d. Comparable GFP⁺ fractions across genotypes indicate that ISG15 loss does not affect infection efficiency.

**Extended Figure 4:**
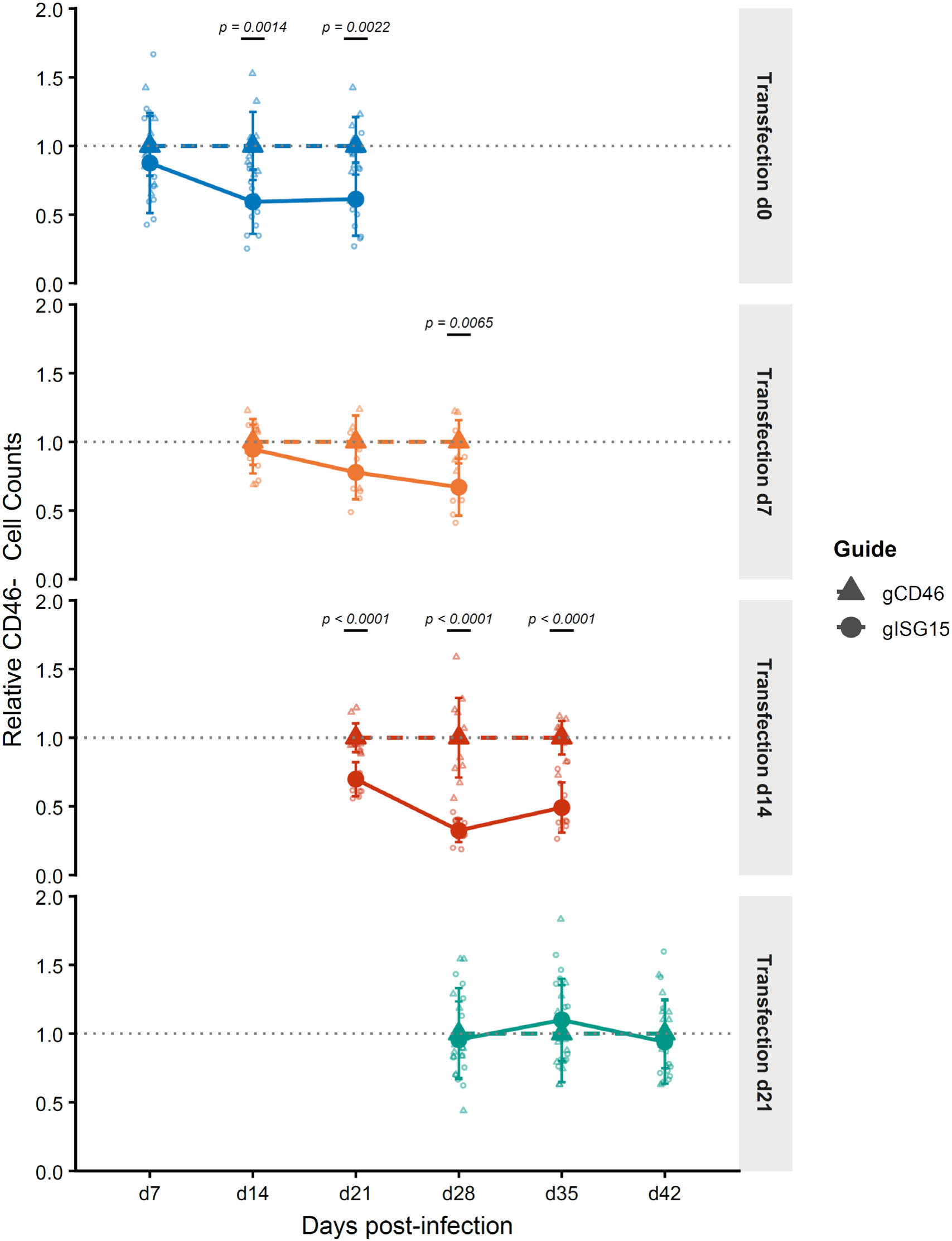
ISG15 dependency is lost between days 14 and 21 post-infection. Related to Figure 3. Relative CD46- cell counts over time in EBV-infected B cells transfected with Cas9-RNP targeting CD46 (gCD46; triangles, dashed line) or ISG15 (gISG15; circles, solid line) at day 0, 7, 14, or 21 post-infection (top to bottom), with proliferation tracked for 21 days after each transfection. *ISG15* knockout reduced CD46- cell counts when performed at days 0, 7, and 14, but had no effect on day 21, indicating that ISG15 dependency is lost between days 14 and 21. Large symbols, mean; error bars, s.d.; small symbols, individual transfections; n = 3 donors. Significance by two-way ANOVA with Šídák’s multiple-comparisons test; p-values shown.

**Extended Figure 5:**
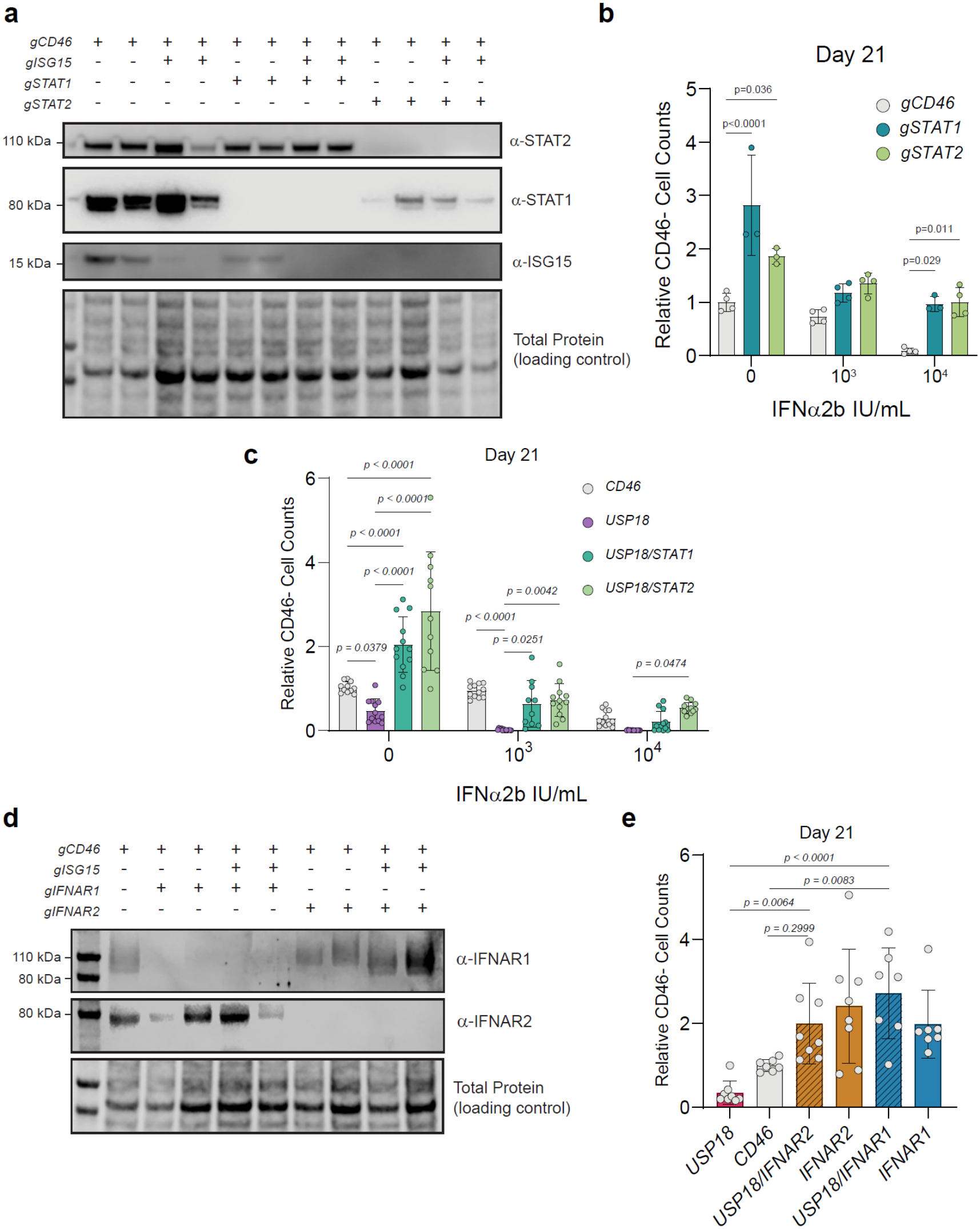
Validation of STAT and IFNAR knockouts and rescue of the ISG15/USP18 growth phenotype. Related to Figure 4. **a)** Western blot analysis of total ISG15, STAT1 and STAT2 levels in LCLs coming from primary B cells transfected with different combinations of sgRNAs, showing successful single and double knockouts. **b)** Effect of different doses of IFN-α2b on the relative CD46- cell counts at day 21 post-infection in STAT1 and STAT2-targeted EBV-infected B cells. Each point is an individual transfection; bars, mean; error bars, s.d.; small symbols, individual transfections. Statistical significance was assessed using 2-way ANOVA followed by Tukey’s multiple comparisons test. **c)** Effect of increasing IFN-α2b doses on relative CD46- cell counts at day 21 post-infection in CD46-, USP18-, USP18/STAT1-, and USP18/STAT2-targeted EBV-infected B cells, showing that co-deletion of *STAT1* or *STAT2* rescues the *USP18*-KO growth defect. Each point is an individual transfection; bars, mean; error bars, s.d. Statistical significance was assessed using two-way ANOVA followed by Tukey’s multiple-comparisons test. **d)** Western blot analysis of IFNAR1 and IFNAR2 levels in LCLs from primary B cells transfected with different sgRNA combinations, confirming single and double knockouts. Total protein, loading control. **e)** Relative CD46- cell counts at day 21 post-infection for USP18-, CD46-, USP18/IFNAR2-, IFNAR2-, USP18/IFNAR1-, and IFNAR1-targeted cells, showing that *IFNAR1* or *IFNAR2* co-deletion rescues the USP18-KO phenotype. Each point is an individual transfection; bars, mean; error bars, s.d. Significance by one-way ANOVA with Šídák’s multiple-comparisons test.

**Extended Figure 6:**
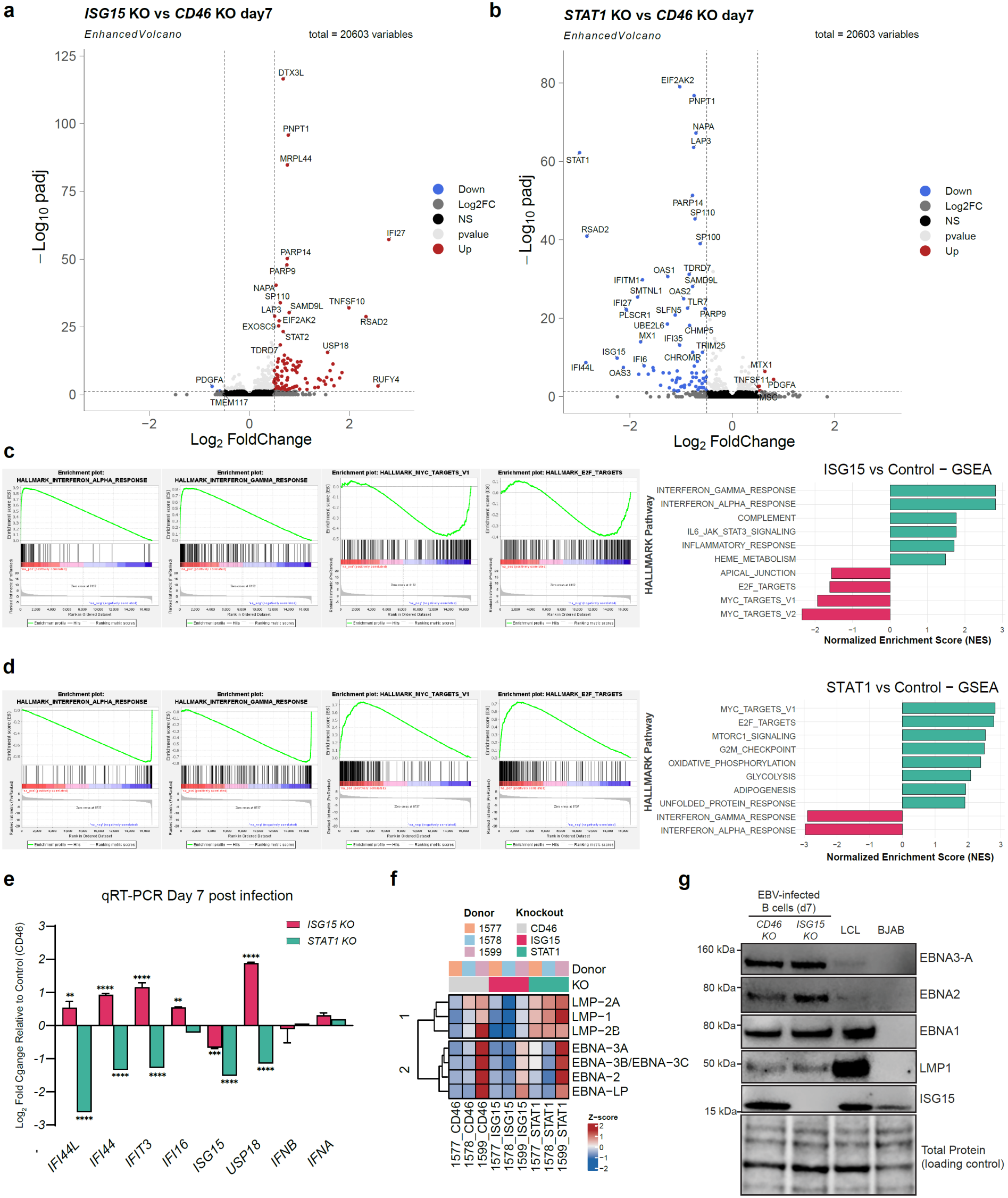
Loss of ISG15 unleashes uncontrolled type I IFN Signaling in early infected B cells, Related to Figure 4. **a,b)** RNA-seq analysis of CD46⁻ sorted cells on day 7 post-infection (n = 3 per genotype). Volcano plots of differentially expressed genes between ISG15/CD46-targeted (**a**) or STAT1/CD46-targeted (**b**) cells and CD46-targeted cells (DESeq2). Red and blue dots denote significantly up- and downregulated genes, respectively (|log₂FC| > 0.5, adjusted *p* < 0.05); grey, not significant. Selected key genes are annotated. **c,d)** Gene Set Enrichment Analysis (GSEA) of ISG15 and STAT1-targeted cells compared to control cells (CD46-targeted only). Bar plots displaying top significant enriched pathways showing opposite direction between ISG15 and STAT1 along with Score plots of selected enriched pathways. **e)** Validation of selected ISGs by qRT-PCR. Relative transcript expression levels are expressed as log_2_ fold change relative to control. Red and green bars depict ISG15- and STAT1-targeted cells, respectively. Statistical significance for each gene was assessed using one-way ANOVA followed by Tukey’s multiple comparisons test. Significance is indicated as: *p* < 0.05 (*)*, p <* 0.01 (**), *p* < 0.001 (***), *p* < 0.0001 (****); n = 3. **f)** Heatmap of normalized Z-scores of EBV latency gene expression (LMP-2A, LMP-1, LMP-2B, EBNA-3A, EBNA-3B/EBNA-3C, EBNA-2, EBNA-LP) from RNA-seq of *CD46*-, *ISG15*-, and *STAT1*-KO EBV-infected B cells at day 7 post-infection (three donors, 1577, 1578, and 1599). Latency gene expression is unchanged in *ISG15* KO relative to *CD46* KO, whereas *STAT1* KO shows a significant increase of LMP1 and a non-significant increase of LMP2A and LMP2B. **g)** Western blot of EBV latency proteins (EBNA3-A, EBNA2, EBNA1, LMP1) and ISG15 in *CD46*- and *ISG15*-KO EBV-infected B cells at day 7 post-infection, with LCL and EBV-negative BJAB references. Total protein, loading control. Latency protein levels are comparable between *CD46* KO and *ISG15* KO.

**Extended Figure 7:**
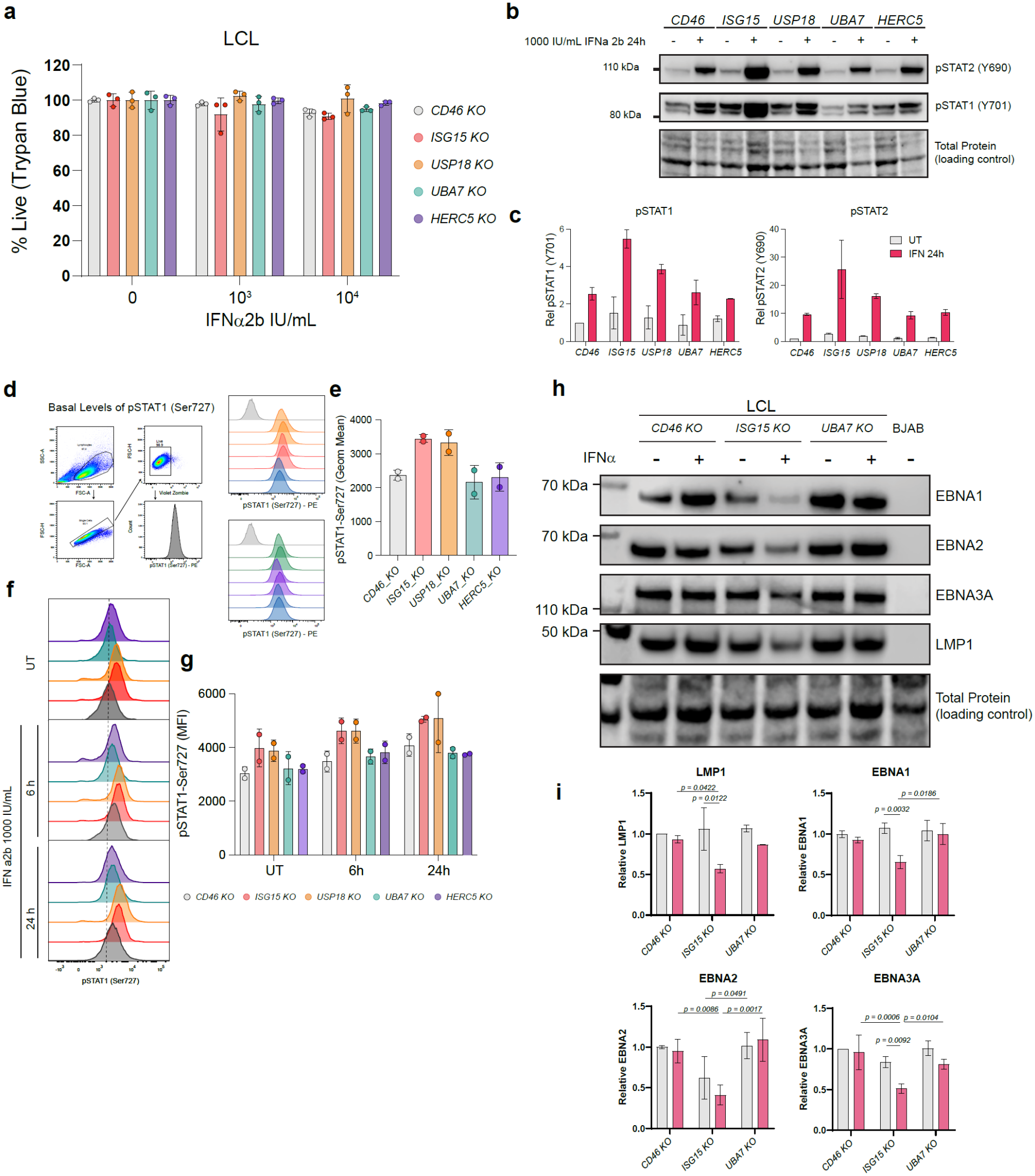
ISG15 and USP18 are responsible for EBV-mediated resistance to interferon in LCLs. **a)** Percentage of live cells across the different KO LCLs treated with increasing doses of IFN-α2b, assessed by Trypan Blue Assay. Statistical significance was assessed using two-way ANOVA followed by Tukey’s multiple comparisons test. Error bars, s.d.; n = 3. **b)** Western blot of phosphorylated STAT1 (Y701) and STAT2 (Y690) in the different KO LCLs, untreated or treated withIFN-α2b (10^3^ IU/mL) for 24 hours. **c)** Quantification of relative pSTAT1 (Y701) and pSTAT2 (Y690) from western blot. White and red bars, untreated and IFN-treated conditions, respectively (n = 2). **d)** Gating strategy for analysis of relative levels of phospho-STAT1 (Ser 727) by phosphoflow accompanied by stacked histograms showing basal levels of intracellular phospho-STAT1 (Ser721) in different KO LCLs. Fluorescence intensity profiles from each condition are overlaid, with each color representing a different gene target. A table with median fluorescence intensity (MFI) values is shown alongside. **e)** Quantification of basal phospho-STAT1 (Ser727) across the different KO LCLs, reported as geometric mean fluorescence intensity (MFI). Each point is an individual biological replicate. **f)** Stacked histograms showing levels of intracellular phospho-STAT1 (Ser721) in different KO LCLs at different time points under treatment with IFN-α2b (10^3^ IU/mL). **g)** Quantification of phospho-STAT1 (Ser727) levels in different KO LCLs at different time points under treatment with IFN-α2b (10^3^ IU/mL). Values are reported as geometric MFI (n = 2). **h)** Western blot of EBV latency proteins (LMP1, EBNA1, EBNA2, EBNA3A) in *CD46*-, *ISG15*-, and *UBA7*-KO LCLs, untreated or treated with IFN-α2b. Total protein, loading control. **i)** Quantification of EBV latency proteins from h (n = 2 for LMP1 and EBNA1; n = 3 for EBNA2 and EBNA3A). Significance by two-way ANOVA with Šídák’s multiple-comparisons test.

**Extended Figure 8:**
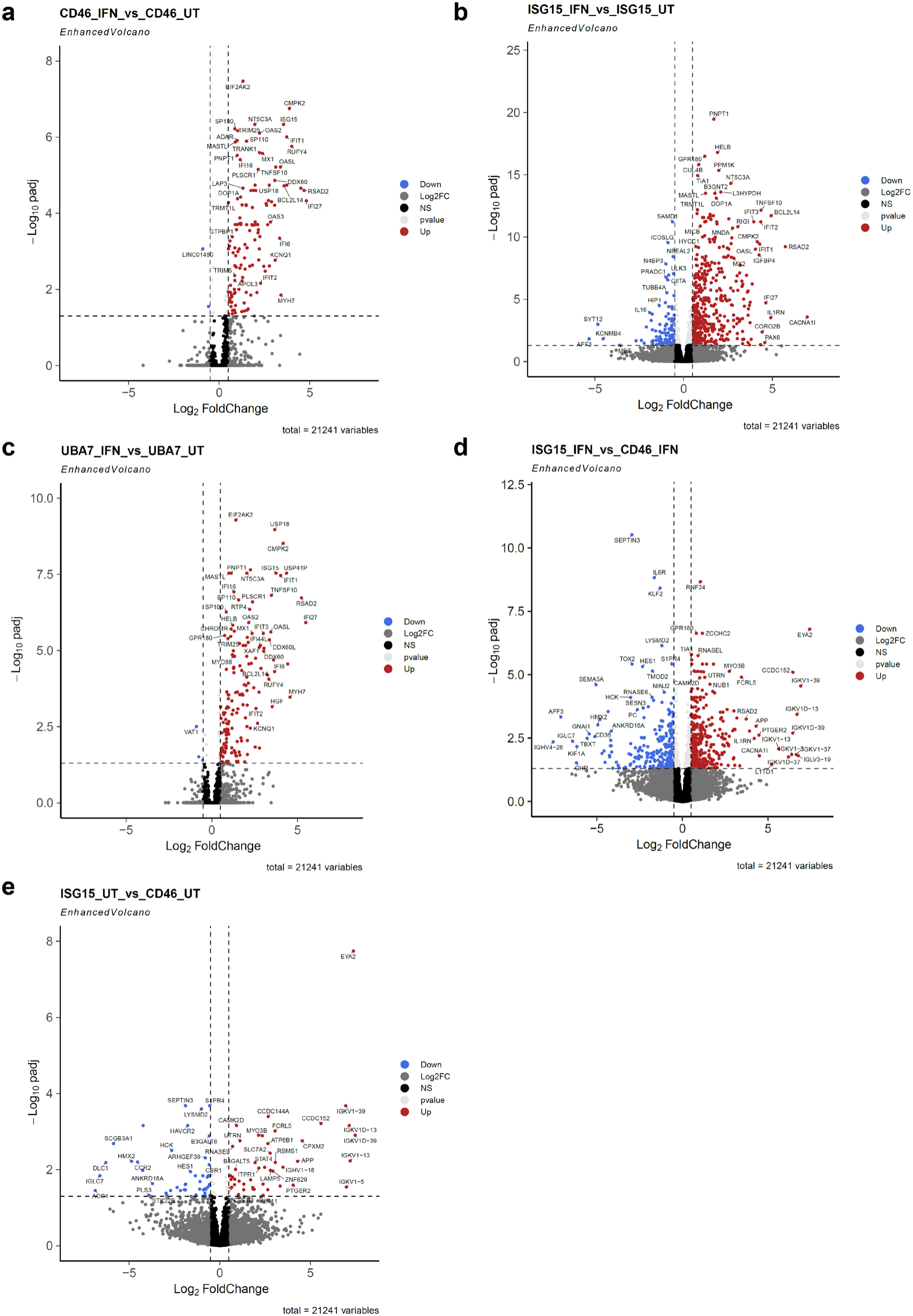
IFN treatment drives a heightened ISG response in ISG15-KO LCLs. Related to Figure 5. **a)** RNA-seq analysis of KO LCLs untreated or treated with IFN-α2b (10³ IU/mL) for 24 h. Volcano plot of differentially expressed genes in IFN-treated versus untreated *CD46* KO LCLs. **b)** Volcano plot of differentially expressed genes in IFN-treated versus untreated *ISG15* KO LCL, with analysis performed using DESeq2. **c)** Volcano plot of differentially expressed genes in IFN-treated versus untreated *UBA7* KO LCL. **d)** Volcano plot of differentially expressed genes in IFN-treated ISG15 KO LCL vs IFN-treated CD46 KO LCL. **e)** Volcano plot of differentially expressed genes in untreated ISG15-KO versus untreated CD46-KO LCLs. Analysis was performed using DESeq2 (n = 3 per condition). Red and blue dots denote significantly up- and downregulated genes, respectively (|log₂FC| > 0.5, adjusted *p* < 0.05); grey, not significant. Selected key genes are annotated.

**Extended Figure 9:**
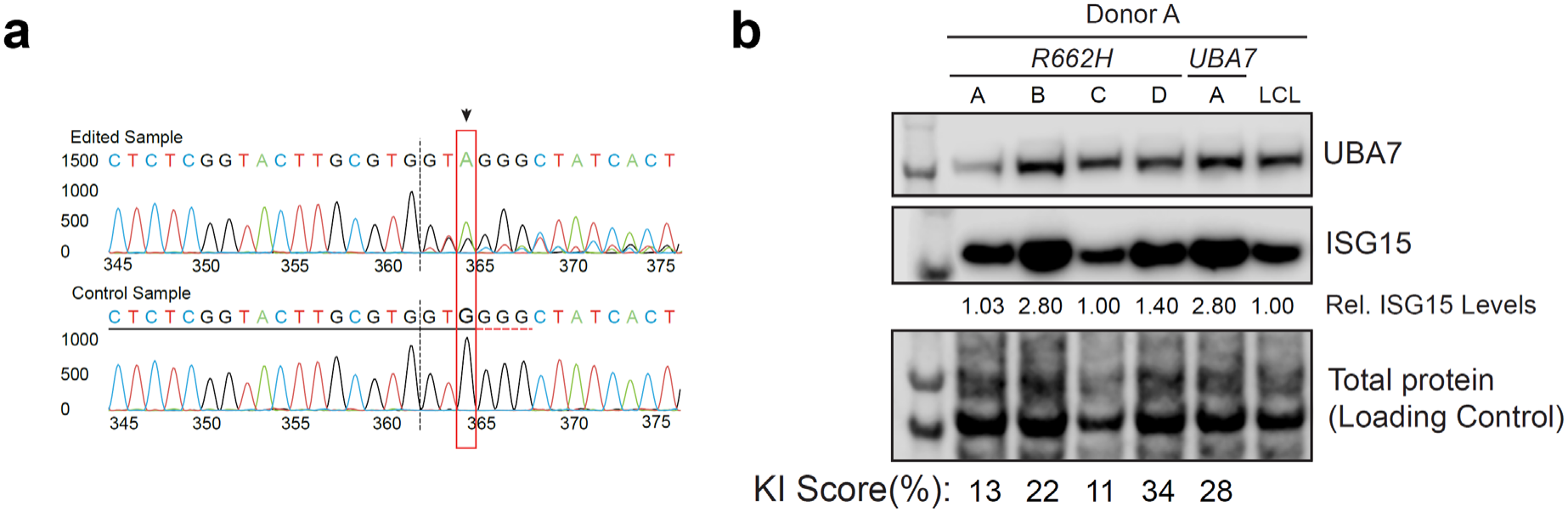
Validation of the UBA7 G251R knock-in and R662H base edit. Related to Figure 6. **a)** Representative Sanger sequencing chromatogram confirming the heterozygous UBA7 G251R knock-in (edited sample, top) versus control (bottom), validating the knock-in strategy in Figure 6d. **b)** Western blot of UBA7 and ISG15 validating the R662H cytosine base edit in Donor A clones (R662H, clones A–D), alongside a UBA7 knockout (clone A) and a wild-type LCL reference. Relative ISG15 levels and knock-in (KI) score (%) are indicated below; total protein, loading control. R662H and UBA7-KO clones show increased free ISG15.

**Extended Figure 10:**
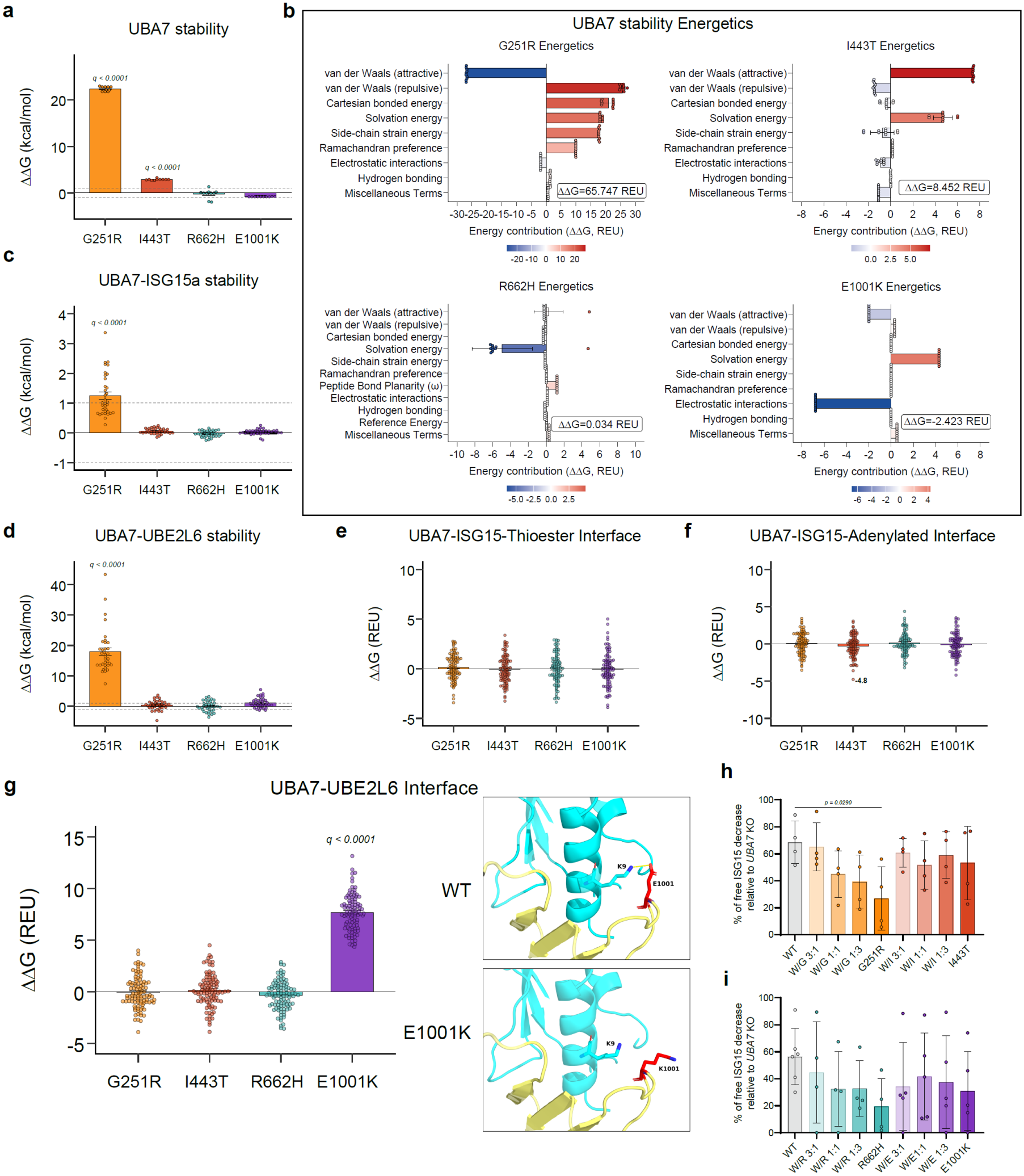
Computational and functional characterization of UBA7 variants. Related to Figure 6. **a)** Predicted change in UBA7 stability (ΔΔG, kcal/mol) for G251R, I443T, R662H, and E1001K, computed with the Rosetta Cartesian_ddg protocol from the relaxed cryo-EM UBA7–UBE2L6–ISG15 structure (PDB 8SEA). Positive ΔΔG indicates predicted destabilization. G251R and I443T are destabilizing, whereas R662H and E1001K have minimal effect. Each point is an independent simulation (n = 10 per variant); bars, mean; error bars, s.e.m.; dashed lines, the ±1 kcal/mol effect threshold. Significance by one-sample t-test against 0 (no effect) with Benjamini–Hochberg FDR correction across the four variants; q-values shown. **b)** Per-term energy decomposition of the Cartesian_ddg UBA7 stability ΔΔG for each variant (total ΔΔG indicated), showing the dominant contributions (van der Waals, Cartesian bonded, solvation, etc.), in Rosetta Energy Units (REU). **c)** Rosetta Flex ddG–predicted change in binding stability of the UBA7–ISG15 complex; G251R is destabilizing. Each point is an independent simulation (n = 35 per variant); bars, mean; error bars, s.e.m.; dashed lines, ±1 kcal/mol. Statistics as in a. **d)** Rosetta Flex ddG–predicted change in binding stability of the UBA7–UBE2L6 complex; G251R is destabilizing. Each point is an independent simulation (n = 35 per variant); bars, mean; error bars, s.e.m.; dashed lines, ±1 kcal/mol. Statistics as in a. **e,f)** Interface ΔΔG (REU) at the UBA7–ISG15 thioester (e) and adenylated (f) interfaces, computed with PyRosetta InterfaceAnalyzerMover; minimal effects for all variants. Each point is an independent simulation (n = 100 per variant); bars, mean; error bars, s.e.m.; dashed lines, ±1 REU. Statistics as in a. **g)** Interface ΔΔG (REU) at the UBA7–UBE2L6 interface (PyRosetta InterfaceAnalyzerMover); E1001K disrupts the interface. Each point is an independent simulation (n = 100 per variant); bars, mean; error bars, s.e.m.; dashed lines, ±1 REU. Statistics as in a. Right, structural detail of the WT (top) and E1001K (bottom) interface showing loss of the E1001–K9 contact. **h,i)** Complementation of *UBA7*-KO LCLs with wild-type UBA7 and varying WT:variant plasmid ratios, quantified as the percentage decrease in free ISG15 relative to *UBA7* KO, for G251R and I443T (h) and R662H and E1001K (i). Each point is an independent experiment; bars, mean; error bars, s.d. Significance by one-way ANOVA with Dunnett’s test.

## Methods

### Human PBMC and Pan-B Cell Isolation

Whole blood buffy coats from adult donors were obtained from Gulf Coast Regional Blood Center. Peripheral blood mononuclear cells (PBMCs) were isolated by gradient centrifugation using Ficoll Histopaque-1077 gradient (Sigma) and SepMate-50 PBMC Isolation Tubes (STEMCELL). Following, PBMCs were resuspended in B cell isolation media (1x PBS, 2% FBS, 2mM EDTA). Enrichment of pan-B cells from human PBMCs were performed using EasySep^TM^ Human B Cell Isolation Kit (STEMCELL) and MojoSort^TM^ Human Pan B Cell Isolation Kit (BioLegend), following manufacturer protocols. B cells were resuspended in RPMI media supplemented with 20% Fetal Bovine Serum (FBS).

### Virus Stock Production

EBV strain B95-8 was obtained using the inducible B95-8 Z-HT cell line as previously reported. Briefly, B95-8 Z-HT cells were stimulated with 4-hydroxytimoxifen to a final concentration of 400nm. After 72 hours of incubation, virions were harvested from cell culture supernatant and filtered using 0.45 μM filtration system.

To produce viral stocks of strains M81 (Type 1) and 725 (Type 2), LCL and BL cell lines, respectively, were treated with 24 ng/mL TPA and 4mM sodium butyrate for 3 days and then pelleted. Cell supernatant was filtered using 0.45 μM then centrifuged at 12,000g at 4°C for 3 hours. After centrifugation, the virus pellet was resuspended in fresh RPMI media supplemented with 15% FBS at 1/100 of the original volume.

### EBV *de novo* B-Cell Infection

Purified and transfected B Cells were infected with the corresponding virus stock (100 uL per 1×10^6^ cells) for 1 hour at 37°C and 5% CO_2_. Cells were centrifuged at 400 g for 5 minutes and resuspended in RPMI supplemented with 20% FBS and incubated in flat bottom 96-well plate at 37°C and 5% CO_2_. Cells were assessed at different time points throughout early infection as indicated in the manuscript.

### Cas9-RNP Transfection

Cas9-RNP complexes were assembled by mixing 10 pmol of TrueCas9 V2 (Thermo Fisher) with 30 pmol of sgRNA (Synthego), for at least 15 min at RT. The sgRNAs used in this study are listed in Table S4. Unless otherwise specified, knockout generation followed a multi-guide strategy, utilizing up to three sgRNAs targeting a 150 bp-spanning region of the gene of interest. Complex assembly and cell resuspension were performed using Neon Buffer T for primary B cell transfection and Neon Buffer R for LCL transfection. Following assembly, Cas9-RNP complexes were mixed with cells, and 5 × 10⁵ cells were transfected using the 10 µL Neon electroporation system. Electroporation parameters were optimized for each cell type: primary B cells (1 pulse, 2150 mV, 20 ms); LCLs, BJABs, and Raji (1 pulse, 1350 mV, 30 ms); BL41 (1350 V, 40 ms, 1 pulse). Immediately after transfection, cells were plated into RPMI medium supplemented with 20% FBS and allowed to recover for at least 1 hour at 37°C and 5% CO₂. In the case of primary B cells, transfections were performed 24 hours after B cell purification and 1 hour prior to EBV infection.

Knock-in experiments were conducted using Cas9-RNP but adding ssODN templates harboring the desired modification (Table S5). Templates were added after 15 minutes of incubation to let the correct assembly of Cas9-RNPs, and previous addition of cells. Electroporation protocols were consistent with those previously described. Five days post-transfection, limiting dilution assays were conducted to isolate clonal populations, plating cells at densities of 30 and 10 per well.

### Cytosine base editing (CBE)

To model the heterozygous state in primary B cells and to generate knockouts without introducing double-strand breaks, cytosine base editing was performed using the Accubase base editor (Synthego). The editor was complexed with sgRNA at a 1:1 sgRNA-to-enzyme molar ratio (50 pmol of enzyme per reaction) and delivered by Neon electroporation, following the Cas9-RNP framework described above. Guide RNAs were designed to introduce premature stop codons in CD46 and UBA7, or the R662H substitution in UBA7 (Table S4); CD46 surface loss served as a proxy for editing activity, allowing gating on edited cells as in the primary screen. Editing was confirmed by Sanger sequencing and quantified as a knock-in (KI) score (Extended Figure 9a).

### Infection and flow cytometry of BL41 and Raji cell lines

CD46-negative sorted *ISG15*-KO or *CD46*-KO BL41 and Raji cells (5×10^5^) were pelleted (350g, 5 min) and infected with GFP-expressing WTw EBV^120^ at an MOI of 0.4 GRU per cell. After 1 h at 37 °C, cells were pelleted, resuspended at 5×10^5^ cells/mL in R20, and cultured. At 2 days post-infection, cells were washed once in FACS buffer (PBS with 2% FBS), and GFP positivity was measured from 50,000 events on a BD FACSCanto II (488 nm laser) and analyzed in FlowJo.

### Validation of knockouts and knock-ins by Sanger Sequencing

After proper isolation of cells, either by sorting of CD46- populations or by limiting dilution assays, genomic DNA was extracted, and PCR of target regions were conducted. Primers were designed to anneal 400–500 bp upstream and downstream of the target sites. The resulting amplicons were assessed for purity before being subjected to Sanger sequencing. Insertion and deletion (indel) efficiencies were analyzed using the Synthego ICE tool by comparing sequencing data from edited samples with control sequences.

### Plasmids and Constructs

The ISG15 reporter constructs were assembled in two steps using the In-Fusion® Snap Assembly Cloning Kit (Takara Bio, cat. #638948). First, a FLAG-tdTomato-P2A cassette was introduced into KpnI/BamHI-digested pCEP4 to generate pCEP4-FlagtdTomato. Flag-ISG15 was then cloned by inserting a gBlock gene fragment (Integrated DNA Technologies, IDT) into the BamHI/XhoI-digested pCEP4-Flag-tdTomato backbone, yielding pCEP4-Flag-tdTomato-P2A-ISG15; the corresponding empty reporter (pCEP4-Flag-tdTomato-P2A-Empty) served as a control. The self-cleaving P2A peptide allows near-equimolar expression of the tdTomato reporter and ISG15 and tracking of transfected (tdTomato+) cells.

For complementation, human UBA7 was expressed from pCAGGS with an N-terminal HA tag. The wild-type construct, pCAGGS-HA-hUBE1L (UBE1L is a former name for UBA7), was a gift from Dong-Er Zhang (Addgene plasmid #12438; http://n2t.net/addgene:12438; RRID:Addgene_12438)^121^, and the G251R, I443T, R662H, and E1001K variants were generated from it by site-directed mutagenesis (GENEWIZ, Azenta Life Sciences, South Plainfield, NJ, USA). All constructs were verified by Sanger sequencing. Plasmids are listed in Table S6.

### ISG15 overexpression and rescue

For ISG15 overexpression and rescue For ISG15 rescue, 1×10^6^ *ISG15*-KO LCLs were transfected with 12 µg of pCEP4-Flag-tdTomato-P2A-ISG15 or pCEP4-Flag-tdTomato-P2A-Empty by Neon electroporation (Buffer R; 1 pulse, 1350 V, 30 ms). At 48 h post-transfection, tdTomato+ cells were sorted (Astrios Cell Sorter, Beckman Coulter) and ISG15 rescue was confirmed by western blot. For ISG15 rescue in newly infected cells, 5×10^5^ EBV-infected primary B cells, previously targeted with either gCD46 or gC46/gISG15, were transfected at day 7 post-infection with 2 µg pCEP4-Flag-tdTomato-P2A-ISG15 or the empty reporter by Neon electroporation (Buffer R; 1 pulse, 1350 V, 30 ms), and outgrowth of CD19+/CD46-/tdTomato+ cells was tracked by flow cytometry over 21 days.

### UBA7 Complementation

UBA7-KO LCLs were complemented by Neon electroporation with pCAGGS-HA-UBA7 (wild type or variant). To model heterozygosity, a fixed total of 12 µg of plasmid per 1 × 10^6^ cells was delivered at wild-type:variant ratios of 3:1, 1:1, and 1:3, alongside wild-type-only and empty-vector controls. 72h after transfection, free and conjugated ISG15 were assessed by western blot, and free ISG15 was quantified as the percentage decrease relative to UBA7 KO.

### Western Blotting

Cells were washed once with PBS, pelleted, and resuspended in 1× RIPA buffer supplemented with protease and phosphatase inhibitors. Protein lysates were sonicated on ice and centrifuged at 14,000 × g for 5 minutes. Supernatants were collected, quantified using the Bradford assay, and diluted in LDS buffer. Proteins were separated on a 4–12% Bis-Tris gel (Thermo Fisher, NP0321BOX) using either MES or MOPS Running Buffer (Thermo Fisher, NP0001) and transferred to PVDF membranes with the Trans-Blot Turbo Transfer System (Bio-Rad) at 25 V, 1.3 A for 12 minutes. Total protein was quantified using a total protein stain (LI-COR, 926–11011) before blocking in 5% milk in 1× TBST for 1 h. Membranes were incubated overnight at 4°C with primary antibodies diluted in 1× TBST containing 5% BSA. The following day, blots were washed in 1× TBST, incubated with secondary antibodies in 5% milk for 1 hour at room temperature, and washed three times for 10 minutes each. Signal detection was performed using HRP substrate (Clarity Max Western ECL substrate, Bio-Rad, Cat. #1705062S; SuperSignal West Femto, ThermoFisher Scientific, cat. #34096), and membranes were imaged on the LI-COR Odyssey XF Imager.

### Flow Cytometry

Single cell suspensions were washed once in FACS Buffer (PBS with 2% FBS) and centrifuged at 350g x 5 min. Cells were stained with indicated fluorochrome-conjugated antibodies targeting surface markers for 15 minutes in the dark at room temperature and rinsed again with FACS Buffer.

For relative quantification of B cell outgrowth, cells were cultured in equal media volumes, and a fixed number of cells were sampled and collected in a 96-well V-bottom plate. After centrifugation at 400 × g for 5 minutes, cells were incubated in 100 µL of staining buffer (FACS Buffer with antibodies) for 15 minutes in the dark at room temperature. Samples were then centrifuged, resuspended in 100 µL of FACS Buffer, and acquired using the BD FACS Canto II with a high-throughput sampler for precise volume collection. Total CD19+ live cell counts on day 2 were used to normalize subsequent cell counts to minimize variability that could result from pipetting errors and the electroporation process. Data analysis was performed using FlowJo software (FlowJo, LLC).

For cell sorting, stained cells were resuspended in 0.5–1 mL of FACS Buffer, depending on cell concentration, and filtered through a 30 µm strainer (CellTrics). Sorting was performed using either the Astrios Cell Sorter (Beckman Coulter) or the Sony SH800 Cell Sorter (Sony Biotechnology). Sorted cells were collected in RPMI medium supplemented with 20% FBS and 2× Streptomycin/Penicillin.

### CellTrace Proliferation Assay

Proliferation of EBV-infected primary B cells was measured by CellTrace Violet (CTV) dye dilution (CellTrace Violet Cell Proliferation Kit, Thermo Fisher Scientific, cat. C34557). Cells were resuspended at 1 × 10^6^ cells/mL in PBS and labeled with 0.5 µM CTV (final concentration; 10-fold diluted from the manufacturer’s protocol to reduce toxicity) for 20 min at 37 °C in the dark. Staining was quenched with 2 volumes of FACS buffer (PBS with 2% FBS), and cells were washed and returned to culture. To capture proliferation across the culture period, CTV was added 24 h after transfection and EBV infection to track division through day 7, and a second CTV labeling (spike-in) was performed on day 8 post-infection to track division through day 14. At days 7 and 14 post-infection, cells were stained with anti-CD46–PE, and CTV dilution was acquired on BD FACS Canto II. Analysis was performed in FlowJo; after gating on single CD46-negative (edited) cells, proliferation was modeled with the FlowJo Proliferation tool. In the histograms, the raw fluorescence distribution, modeled generations, and proliferation fit are shown.

For the sorting experiment (Figure 3i–j), CTV-labeled EBV-infected B cells were analyzed at day 5 post-infection, and live (Zombie NIR-negative) CD19+ cells were sorted into proliferating (CTV-diluted, CTV-) and nonproliferating (CTV-undiluted, CTV+) fractions on an Astrios Cell Sorter (Beckman Coulter) for downstream western blotting.

### BrdU Assay

The BD Pharmingen BrdU kit (Cat # 559619) was used to determine cell cycle stage following manufacturer protocol. Briefly, cells were incubated with 1 mM BrdU for 2h at 37°C, washed with FACS buffer and fixed in Cytofix/Cytoperm buffer for 30 minutes at room temperature. After washing with Perm/Wash buffer, cells were permeabilized with Cytoperm Plus buffer for 10 minutes at 4°C, washed, and re-fixed for 5 minutes at room temperature. DNase treatment was carried out for 1 hour at 37°C, followed by staining with FITC-conjugated anti-BrdU antibody for 15 minutes. Finally, cells were incubated with 7-AAD for 15 minutes at room temperature and analyzed on a BD FACS Canto II.

### Phosphoflow

For intracellular staining of phosphorylated proteins, cells were first resuspended in 1x PBS and spun down at 350xg for 5 minutes. Live/dead discrimination was performed by incubation with Fixable Zombie Violet Viability dye for Live/Dead for 15 minutes at RT. Cells were then stained for extracellular markers in FACS Buffer as described above. Cells were fixed (Biolegend Cat 420801) at 37°C for 15 min and centrifuged at 350g at room temperature for 5 minutes. After two washes with FACS buffer, cells were permeabilized using pre-chilled True-Phos^TM^ Permeabilization Buffer (BioLegend) at -20°C for at least 60 minutes followed by centrifugation at 1000g for 5 minutes. Cells were incubated with fluorochrome-conjugated antibodies targeting phosphoproteins for 30 minutes in the dark. Finally, cells were washed in FACS buffer and acquired on a BD FACSCanto II.

### IFN Treatment

Targeted primary B cells were infected with EBV for 1 h at 37°C, then washed and resuspended in RPMI media complemented with 20% FBS and the indicated concentration of human recombinant IFN-α2b (Proteintech, Cat# HZ-1072, and PBL Assay Science, Cat# 11105-1). Previous reports indicated that EBV-infected B-cells response to IFN, *in vitro*, relies not only on the IFN dose used but also on the initial cell density^86^. In our approach, the initial cell density is 2.5×10^6^ primary B-cells/mL and we observed that an inhibitory effect starts when a 10^3^ IU/mL IFN-α2b is used (data not shown).

In the case of LCLs, cells were washed with PBS and incubated in RPMI supplemented with 10% FBS and the indicated concentration of IFN-α2b for the corresponding time. Cells were plated at an initial cell density of 2×10^5^ cells/mL.

### RNA Sequencing

Cells were collected and dead cells were removed using a Ficoll gradient. RNA was extracted using the RNeasy Micro and Mini kits (Qiagen, Cat# 74104), including on-column DNase digestion. Poly(A) mRNA was isolated using the NEBNext Poly(A) mRNA Magnetic Isolation Module (E7490S), and libraries were prepared using the NEBNext Ultra II RNA Library Prep Kit (E770S) with indexing (E7500S). Libraries were quantified with Qubit dsDNA BR Assay and quality control was performed using High Sensitivity D1000 ScreenTape Assay on 4150 TapeStation System. Libraries pool was sequenced on a NovaSeq X Plus using 150 bp paired end (PE) reads. Reads were trimmed with Trimmomatic and aligned, using Hisat2, against a genomic reference constructed from the human genome (Grch38) with type 1 EBV genome (NC_007605). Samtools was then used to generate bam files. Differential gene expression analysis was carried out using DESeq2.

### Structural Modeling

Protein stability was assessed using the Rosetta Cartesian ddg protocol^122^, with the cryo-EM structure of the human UBA7-UBE2L6-ISG15 complex (PDB: 8SEA)^72^ serving as the starting model. Prior to mutagenesis, the structure was refined using Cartesian FastRelax with ref2015_cart score function to optimize backbone and side-chain geometry and alleviate steric clashes. Subsequently, mutant structures were generated individually and locally optimized using Cartesian minimization, and ΔΔG values were calculated as the difference in free energies between mutant and wild-type structures, where positive values predicted destabilization and negative values indicated predicted stabilization.

Next, to evaluate the effects of UBA7 variants on protein-protein interactions, the Rosetta Flex ddG protocol was applied to predict changes in binding stability with the interacting partners ISG15 and UBE2L6. Starting from the relaxed cryo-EM structure (PDB:8SEA), local backbone conformational sampling was performed using the Backrub algorithm, followed by mutant introduction, side-chain repacking, and torsional minimization. Binding free energy changes were calculated by comparing the predicted binding energies of mutant and wild-type complexes over an ensemble of sampled conformations. Finally, interface-specific effects were evaluated using PyRosetta, whereby mutations were introduced using MutateResidue, followed by local side-chain repacking and minimization. Interface binding energies were then calculated with InterfaceAnalyzerMover, and ΔΔG values were determined relative to the wild-type complex.

### DNA extraction, Whole-genome Sequencing and Variant-calling

Genomic DNA from whole blood, peripheral blood mononuclear cells (PBMCs), buccal swabs or formalin-fixed paraffin-embedded (FFPE) Tissue blocks was purified by Blood and Cell Culture DNA Mini kit, DNeasy Blood and Tissue Kit (Qiagen) or E.Z.N.A. Tissue DNA Kit (Omega Bio-tek) according to manufacturer’s instructions. The quantity and quality were assessed by Quant-iT PicoGreen dsDNA Assay Kit (Invitrogen) and agarose gel electrophoresis. All whole-genome sequencing libraries were prepared using TruSeq Nano DNA Library Prep Kit (Illumina). Whole-genome sequencing was then performed for the germline samples with minimum 30x sequencing throughput, with read-format of 2×151 bp, by Illumina HiSeq X. For whole exome sequencing (WES) of sample from P4, the library was constructed using the SureSelect Human All Exon 50Mb Kit (Agilent Technologies) and sequenced using the Illumina HiSeq Sequencing System (Illumina). WES produced 100 bp paired-end reads and ∼50-100X sequence coverage for targeted regions. The sequencing reads were aligned using BWA-MEM (v0.7.17)^123^ to the hs37d5 human reference genome. Polymerase chain reaction (PCR) duplicates were subsequently marked by Sambamba (v0.6.5) ^124^. Germline short-variants were called using DeepVariant (v1.4.0)^125^ and wAnnovar (October 2021)^126^ was used to annotate the variants against the RefSeq reference database. For patients and their family members enrolled at or through the NIH, all patients signed written informed consents on studies approved by the NIH Institutional Review Board (NCT03206099, NCT00246857, NCT00032513, NCT01306084, NCT00001355). The patient enrolled in China signed written informed consent on a study approved by the Shanghai Rui Jin Hospital Review Board (NCT02825147). The patient and family members enrolled in Turkey also signed consent and the study was approved by the Marmara University Ethics Committee (Approval No. 2013.0200). The NIAID Centralized Sequencing Program database has ∼1,000 persons from unique families enrolled. Following genomic sequencing, *UBA7* variants were confirmed by PCR amplification and Sanger dideoxy sequencing using genomic DNA isolated from patient blood or alternative tissues due to limited sample availability (FFPE Tissue blocks for P4).WGS data for P1 and P3 are available under dbGaP accession number phs001899.v2.p1 and WES data for P4 is available under dbGaP accession number phs004728.v1.p1.

### Patient information

Patient-level clinical data are restricted to protect participant privacy and are subject to the terms of the study’s ethics approval and consent. To request access, contact the corresponding authors.

## Supplemental Tables

Table S1. Raw data of Screen on Day 21, related to Figure 2.

Table S2. Differential Expression Analysis of RNA-seq in Early Infection, related to Figure 4.

Table S3. Differential Expression Analysis of RNA-seq in IFN-treated LCLs, related to Figure 5.

Table S4. List of sgRNA used in this work, related to Methods.

Table S5. List of Alt-R HDR Donor oligos used in this work, related to Methods.

Table S6. List of plasmids and constructs used in this work, related to Methods.

