## Supplementary material for "Discovery of Cell-Intrinsic Regulators of Epstein-Barr Virus Infection via Targeted CRISPR Screening": Table S4 Synthetic sgRNAs

| **Table S4 Synthetic sgRNAs** | | | |
| --- | --- | --- | --- |
| *Gene* | sgRNA-1 | sgRNA-2 | sgRNA-3 |
| *ADAM28* | CAAUGUUCUGCUGCAAAUCG | UCCUGUCCAUCCCGAUGUAU | UUCAGGGGCUACUUCAGUCA |
| *AFF3* | GUAGUGCUACAGAUAGACGA | UGUUCAUCGAUCUUGUUCAC | UCCAAUCAGAGUCAUCUCGU |
| *AIM2* | UUUGCUUUCAGUACCAUAAC | GAAACAGAUGGUGGCCCAGC | GGAGAUGUUUCAUGCUACAG |
| *ALDH1L2* | GGUGGCCCUCUUUGCGGAGG | UUUCAAAAACAAGCUGAAGU | CCAAGAUGCACUCACCCAGA |
| *ANK2* | GGAUGUGGCAUCAGUCCUAU | CCAUUUGUAGUGGCCGCAUC | AGGCGGGAGGCAAUAUGUAA |
| *ARIH1* | UCGCGCCAUGGACUCGGACG | GGACAGCGGCGCCGAGGAGG | GCUCCACCUCGCCCAGAUCC |
| *ATXN1* | CCGGGCAACCCUGGUGGCCG | CUCGGAGGACCGGCUGGUGG | UUCGUUGCUCCGCUCUUGGU |
| *BACH2* | CCAAAAAUAUUCACUGCAUG | AGAGAAUAUCCUUUUUCCGC | GUGGACUCAUACACAUACAU |
| *CAMK2D* | GUUUUACUUACACAGAUCCA | GAAGUUUCCAUCACCAGAAU | UAGUAAGCAUUUUAUUGAUG |
| *CCDC50* | ACAGGUCUUUGUAGCGCUUC | GGUGGCUAAGCAGCUCCAAG | UGUUCCAGUUGAGCAUCAUU |
| *CCNB1* | UACCUUCUUCAUAGGCAUUU | UGAGGCCAAGAACAGCUCUU | AAAUAAGGCGAAGAUCAACA |
| *CCR6* | CCGGUACAUCGCCAUUGUAC | UUGUUCUUACUCUCCCAUUC | GCCUUUUAGCAACUUGCACG |
| *CD46* | GAGAAACAUGUCCAUAUAUA | AACUCGUAAGUCCCAUUUGC | UUGCUCCUUAGAGGAAAUAA |
| *CD46_KO_CBE* | AGGAAAGCGCCAGGAAGGAA |  |  |
| *CDK6* | CCAGGCGGCAUGGAGAAGGA | CGGGGAGGGCGCCUAUGGGA | CGCGCUUCAACGCCACGAAA |
| *CENPE* | CAUACCAUCUUUAGGAUGGU | GAUUUUGGAAAGCAGAGAGA | GUUCAUUAAUACUCACCAAA |
| *CERS6* | AGAUGGCAGGGAUCUUAGCC | GGACCUGAAGAACACGGAGG | CCGCACCAUGAAGAUACAGA |
| *CHEK2* | GGGACUGGGUAACGCUGCCA | GGUCGUGAUGUCUCGGGAGU | GUUUGGCAUCGUGCUGGUAG |
| *COBLL1* | GGAAGUGGUGCCUUGGCUUU | AGAAUCCACUGCUUUCAUCA | GUAGAUUUGAUAAUAUCCCC |
| *CR1* | CAAGAAGCCCGGAGCCUGUC | UGUGGUGCUGCUUGCGCUGC | GCCCGGGCGGACGAGGAACC |
| *CREB3L2* | UGAUCUCAUCUUCACGGCUC | GGAACCUUCCCCGACGUCCC | CUCCCUGUGCGAGGAGCCUC |
| *CSGALNACT1* | AAAUCCACGCAAGCAGCCCC | AUGUUGGCCUGCACCCCAAA | UGGUACCCCUCCUUCCCCGU |
| *DIAPH3* | AAUAUUACAAUCAGCUGGCA | AUCCGCAUUCCUGGAAGUGG | GCGGAGGAGGAAGUGCUGAG |
| *DPYD* | GAGGGACCCAUUAAUAUUGG | UUCCACAAGUCAGACCAAGU | UUAAUUUUGCAGAACUAUUA |
| *DUSP2* | GGCGCGCGAGCUGGAGUGCG | GGCGGAACGCACGCUGCUGC | CGCCGCAGCAGCGCGUUCCA |
| *ENTPD1* | UCUGCUGGGCAAAUUCAGUC | AACUACCCCUUUGACUUCCA | AAGUGAAGAGUUGGCAGACA |
| *FCRL5* | AAUGGUACCAUCGGUACCUU | GAGAGUGACCCUCACUUGCA | CCUCUUCAGCAAGGACACCC |
| *GLCCI* | GUAGGGCACCGUGGCGCGGA | CGCACCGUUCCCGCUCCCGG | CCUCUGCGACGGGGGAUGAG |
| *GPCPD1* | GGAGAAGUUUUUGCGAUAUG | CUUUCACCUGUGUCAUUCUC | ACAUUAACCUUAUGAUGUUA |
| *GPHN* | CGUAAAAGGUCAAUGGCAUG | GAGGGGAAAGAGGGGGAGGU | AGGAGUUCAAUGUGAGGAAG |
| *GPR137B* | CACGAAGAGCGUGUCAUUAA | GAAUUUAACCUGUGCUGUGC | UUCCAGGUUGCCCCUCUACC |
| *HERC5* | CAGAUUAUCUUUGAGGCAGG | AGAAAAUUUCUAAAGCUUCU | CAACAACUGGGAGAGCCUUG |
| *HMGB2* | GGAUCUGUCAACAUGGGUAA | CCGGCAGGUCUGCACGAAGA | GGAGAAUUCCGCGAAAUUGA |
| *IFI16* | CUGAAGCUUACCUGAGCUCC | GUGCUGCUUGUGGAGGGUGC | GACCAGCCCUAUCAAGAAAG |
| *IFI44* | AAACUCCAUUACGGAAUCCA | UAUAGUGAAGAUCAUAUUAU | UAGUAUCUUGAAGUGCAAAA |
| *IFI44L* | CUCUAUAAGUCUAGUGUUCA | UCAGGGAUGUACUAUAACAA | AAUAUAAUUUCCAAGCAUAA |
| *IFI6* | GAAAAAGUGCUCGGAGAGCU | CCUCCAGGACUCGCAGUCGC | ACCUCCUCCGACGGCCAUGA |
| *IFIT3* | CUGCCUCGUUGUUACCAUCU | CAGUGUUUAAAAAUUCAAUC | GUCUUCCUUGAAUAAGUUCC |
| *IFNAR1* | UUUACUUUAAAGAACUGGGA | GAGUGAAGAAAAGUUGCAUU | AAACACUUCUUCAUGGUAUG |
| *IFNAR2* | UGAGUGGAGAAGCACACACG | UCAGUUGCUCACACAAUUUC | UAAACCAGAAGAUUUGAAGG |
| *IKZF2* | UCAGUUUACCAUUCGGAAGC | CACCUCGCUGCUCUCAAUUA | UGAUCUCAUCUUCACGGCUC |
| *IQGAP2* | UUCUAGGAGUUGUAGCUGUA | CACUAAUAUUCGCAGUAGGU | CGAGUUUCUGUGAUUUAGCA |
| *IRAK3* | GGCCCCACAGUUCCCCGCCA | GACCUGCCGCCCGCGCUGCU | GACGGCGCGCUGGGCUGGCG |
| *IRF4* | CACGCGGGGCAUGAACCUGG | GCGCGGUGAGCUGCGGCAAC | AGAGCAUCUUCCGCAUCCCC |
| *ISG15* | CUGACGGUGAAGAUGCUGGC | CUUCAGCUCUGACACCGACA | CCCGAGCGGUGUGGCGCUGC |
| *ISG20* | AGUCCAUGGCCACCACCUCA | UGCAGCCUCGUGAACGUCCA | CGGUGAUCUCUCCCUCAGGC |
| *JAZF1* | GCAGGUAUUGGAGAAGAAGG | UGUCCUCGAUGUGCUCGAUG | GGCAGGAGUUUCCGCGCGCC |
| *LRRK1* | GCCCUGUGAUUUACCUGGUA | GGCAGCGUAUUUUGGACACA | CCCGGCAGCCUAUGGGGAUC |
| *MAML3* | AGUAGCCUGAACAGCAGCCU | GGAGCAGCGGGAGUACUAUU | GGGCCCCGGCGGCGGUUCGG |
| *MAN1A1* | CUGGGCGGGGGGCUCGGCGG | GCGGGAGCGAUGCCCGUGGG | GCACGAACUUCUCCGUCAGG |
| *MDM2* | UACAGGGACGCCAUCGAAUC | CAGAGCCAGGCUUUCAUCAA | GAAAAUUCAGAUGAAUUAUC |
| *MGLL* | GUUGGCCACGGACAGAGCGA | ACACAUCCCUGACGAAAACG | GUGGUCUGCUUACCAUGGAG |
| *MKNK2* | AGCUUCUCGGGCAGGUUUGA | GGCAGACGUCUACCAGCUGC | GGUUGAUGCAGGUCUGCACU |
| *MLLT3* | CUGCCCGCAGUGUGCCGUGC | GAUGGUGUUCGUACGCGGUC | UAGGAAAGCUUUCGUGCAAG |
| *MYC* | GCUGCACCGAGUCGUAGUCG | GCAGAGCGAGCUGCAGCCCC | CGGAGCGGCGGCUAGGGGAC |
| *MZB1* | CUGCAGAGCUGUGGCUUACC | AUCAUCCAGUUGUGGGGCUG | GCUGCUGCUGCUGGGAGCCU |
| *NEDD9* | AACCGGGUGAAGCUUCUGAU | ACCGUCAUAGAGCAGAACAC | CAAUGUCCCAGAGUGUGCCG |
| *NTNG1* | UUUGUCAUGUCCGUGGAUUC | ACUCAGAUUUACACGGAAGA | CCCAAAGGGCAUGAAUCGAC |
| *P4HA1* | GCUGAGGACUGCUUUGAGUU | GUUCCAUCCACAGUUCCGUA | AGCUAUGCGGUAUAUCAGCA |
| *P4HB* | CAGGACGUGGUCCUCCUCCU | GCGCCGCGCUCUGCUGUGCC | ACUCCACCAGCAGGUACUUG |
| *PDE4D* | AAUGGCUCAGCAGACAAGCC | UCUUCGUUCAGCCACGGGUU | AACCGAUUUCCUCGCUGUCU |
| *PLAC8* | UGCACUGAAAAUGCAAGCUC | GGAGUUCUGGGGGGCCGGAC | UGCGGAGUCUGUAAGUGUGU |
| *POU2AF1* | UACUCGGUGUAAGGUGUCCA | GGGAGAGCCAGCCGGCACAC | CCUUCCAUGUCCAGGCAGGA |
| *PRDM1* | GUUGGCAGGGAUGGGCUUAA | GAAGUGGUGAAGCUCCCCUC | CUCUCCCCGGGAGCAAAACC |
| *PTEN* | AUGUGCAUAUUUAUUACAUC | AUAACUUACCUUUUUGUCUC | UUUAUUGGAAAACAGAUUUU |
| *RBPJ* | CAUAAUGGAUGUAGCCAUCU | AGUAGAGCCAUACCAAUCUU | GGAAAAUCACAACAUUCAAA |
| *SCARB1* | CACGGUGUCGUUGUUGUUGA | AGCCGUGGGACUUGGAGGGC | AGGGCAGCCUCACCAAGACC |
| *SCMH1* | CGCCUUCGCCUGCGCCUUGA | AAUUGGAAGCACAGGACCCC | CAGCUGAAAUCCAGCCUAUU |
| *SESN3* | GACCCUCGCCGGCAGGACCC | ACCUGCUCUGUACCAACUGC | CCCGCAGCCACGAUGAACCG |
| *SETBP1* | CCCGGUGGGCGGAGAGCGCA | GGGGGCUUGGCUGAGGAGAC | GGAGCUGCUUAAGGUUUCCC |
| *SH3RF3* | GUCCUCGCCCGCCCCCGCGG | GAGGGCGACGAGGACAGGCC | GGCGCCUCCCCCAUGCUGCU |
| *SKAP1* | CUUGCAGGCAAGCAGCCCAA | GGAAUCUCUUCGCAGGUGGG | CUCAUAGCUGCGCCUAUCCU |
| *SLAMF1* | CCCAAAGAUUCUCCGGCAGU | UUGCCAUUGUGACGACAAUG | UCUCUUGAUCCAUCCGAAGC |
| *SLAMF7* | CAGCCAAUGAGUCCCAUAAU | GACCAAUCUGACAUGCUGCA | UGGUGACUUUAGGCUUUGAC |
| *SPI1* | GUGGCACCAUGGGGGUAUCG | GAGCUCCGUGAAGUUGUUCU | GGGGGUGGAAGUCCCAGUAA |
| *SRGN* | AAAAGUCCACUUACGGAAAA | CUCGGGCAGGUUAUCCUACG | CCAAUGUUCGAACUACUUCC |
| *SSBP2* | GGCACAAGCAUGUACGGCAA | GCGGAGACACUUACUUCUCC | CGCACGCACUCGCACACUCU |
| *SSR4* | GACCCUGUUCUUGCAUGUCA | GGAAAUGACAGCGUCAGAAG | CCCCGCAGCCGAGGCCUGCC |
| *STAT1* | AAAGCUGGUGAACCUGCUCC | UUCCCUAUAGGAUGUCUCAG | AGUGGUUAGAAAAGCAAGAC |
| *STAT2* | CAGAGCCCAAAUGGCGCAGU | CUCGCACAGCCUCCUGCCUG | CCUGAAGGCCUCACCAGUUC |
| *TACC1* | ACGUGGUCUGCGGUACGCGG | CUUGCGAAUCCUCCUCCUCG | CGCUCAUGGCGUUCAGCCCG |
| *TMSB10* | GGAAAUCGCCAGCUUCGAUA |  |  |
| *TMSB4X* | UUCUCGAUCUCAGCCAUAUC |  |  |
| *TP53* | CGCUAUCUGAGCAGCGCUCA | GUGCUGUGACUGCUUGUAGA | CAACAAGAUGUUUUGCCAAC |
| *TRIM25* | AGCACGACAGCUCCUCGGCC | CUGCGGUCGCGCCUGGUAGA | GAAUGAGACGUGGGCAGUCC |
| *UBA7* | UCCCAUCCACAGGUAUGUGC | GCCAAGAACUUGGUUCUGAU | GCCAGGUCGGACCAGCAGGU |
| *UBA7_KO_CBE* | CCUGCAGGGCCUGGGGGCCG | UCGGACCAGCAGGUGGGGUG |  |
| *UBA7_G251R_KI* | CUCUCGGUACUUGCGUGGUG |  |  |
| *UBA7_R662H_KI* | AGUUCUGUGGACGCACUCUC |  |  |
| *UBA7_R662H_CBE* | AGUUCUGUGGACGCACUCUC |  |  |
| *UBE2L6* | UUGAUCAUGGGAGGCUUGAA | CUUUCAGGUGGUAGGGAGGU | UCUCACUGCUGAUGAUGGGC |
| *USP18* | GGCUGAGUCCUCGCAGUCCC | AGGGCCUGGGACUACCCUCA | GGAGUGAUCACGAAUGAGCA |
| *UST* | UGCAGAAGCCGUAGUCCCGG | CCCGACGCUUCCAGCUGCCC | CCAGGGAUCCGCGCCGCCGC |
| *VAV3* | CGUGGAAGCAGUGCGCGCAG | GAACACCUGAGCCGAGUCCC | GGCGCACUCCAUCAACCUGA |
| *XBP1* | CCCGUCGGCCGGGUUCGGCG | CGCCUCCGCCGCCGGAGCCC | AGCGAGCGGGGGGCUGCCCC |
| *ZC3H12C* | UGAGUCUUAGUUAUCAAGCC | UCUGAAGAGAAUGCAAGCUC | AACAGUAGAAAACCCAAGUA |
| *ZEB2* | ACAGAGCUUGGCUCACGUGU | CGUCUCCUGGUCCAGAGGGU | UAGAAUCUCGUUGUUGUGCC |
| *ZNF318* | GCUGACUGGGGGCUUUCGGC | GCACAAUAAGAAGCACACAC | AUUAUGAUGCUGGCAAUCAC |
