## Supplementary material for "Discovery of Cell-Intrinsic Regulators of Epstein-Barr Virus Infection via Targeted CRISPR Screening": Table S5

| **Table S5 Alt-R HDR Donor Oligos** | |
| --- | --- |
| *UBA7_G251R_ssDNA+* | TGTCTCACAGTCTTGGGTCTCTTGACTTCAGTGATAGCCCTACCACGCAAGTACCGAGAGAAAGTTGTTGTGTCTCCAATCTC |
| *UBA7_G251wt_ssDNA+* | TGTCTCACAGTCTTGGGTCTCTTGACTTCAGTGATAGCCCCACCACGCAAGTACCGAGAGAAAGTTGTTGTGTCTCCAATCTC |
| *UBA7_R662H_ssDNA+* | GCCAAGAGCCCACGCCACACAGTCTTGCCAGTTCTGTGGATGCACTCTCAGGACCCCAAGCACTGGCTTCAGTAAGGTGAGTGTCT |
| *UBA7_R662wt_ssDNA+* | GCCAAGAGCCCACGCCACACAGTCTTGCCAGTTCTGTGGACGCACTCTCAGGACCCCAAGCACTGGCTTCAGTAAGGTGAGTGTCT |
