## Supplementary material for "Discovery of Cell-Intrinsic Regulators of Epstein-Barr Virus Infection via Targeted CRISPR Screening": Table S6-Plasmids

### **Table S6. Plasmids used in this study**

| **Plasmid** | **Insert / description** | **Backbone** | **Source** | **Used in** |
| --- | --- | --- | --- | --- |
| pCEP4-Flag-tdTomato-P2A-ISG15 | FLAG-ISG15 co-expressed with a tdTomato reporter via a self-cleaving P2A peptide | pCEP4 | This study | ISG15 rescue and overexpression (Ext. Fig. 2e–i) |
| pCEP4-Flag-tdTomato-P2A-Empty | tdTomato reporter only (no ISG15); transfection/expression control | pCEP4 | This study | Reporter control (Ext. Fig. 2e–i) |
| pCEP4-Flag-tdTomato | FLAG-tdTomato-P2A cassette (cloning intermediate) | pCEP4 | This study | Intermediate backbone |
| pCAGGS-HA-UBA7 (WT) (pCAGGS-HA-hUBE1L) | HA-tagged wild-type human UBA7 (UBE1L) | pCAGGS | Gift from Dong-Er Zhang (Addgene #12438; RRID:Addgene_12438) | UBA7-KO complementation (Fig. 6h–j; Ext. Fig. 10h–i) |
| pCAGGS-HA-UBA7 G251R | HA-UBA7, G251R variant | pCAGGS | This study | Complementation (Fig. 6h–j) |
| pCAGGS-HA-UBA7 I443T | HA-UBA7, I443T variant | pCAGGS | This study | Complementation (Fig. 6h–j) |
| pCAGGS-HA-UBA7 R662H | HA-UBA7, R662H variant | pCAGGS | This study | Complementation (Fig. 6h–j) |
| pCAGGS-HA-UBA7 E1001K | HA-UBA7, E1001K variant | pCAGGS | This study | Complementation (Fig. 6h–j) |

*All constructs were verified by whole plasmid sequencing (Plasmid EZ Service-Genewiz from Azenta Life Sciences).*
